# Greater OFF Burden Is Associated with Faster Decline in Balance and Freezing in Parkinson’s Disease

**DOI:** 10.64898/2026.12.11.26370063

**Authors:** David Ledingham, Sahana Sathyanarayana, Robyn Iredale, Victoria Foster, Debra Galley, Mark R Baker, Nicola Pavese

## Abstract

**Background:** Motor fluctuations are common in Parkinson’s disease and influence treatment decisions, including selection for device-aided therapy. Whether their onset or severity is associated with faster motor decline is unclear.

**Objectives:** To test whether OFF onset or burden is associated with motor decline.

**Methods:** In 723 participants with sporadic Parkinson’s disease from the Parkinson’s Precision Medicine Initiative cohort, mixed models tested whether total motor examination and postural instability and gait difficulty (PIGD) slopes changed after first OFF, beyond disease duration. We then tested associations of average and accumulated OFF burden (items 4.3 + 4.4) with PIGD decline, adjusting for disease duration, dopamine-transporter binding and non-motor features. ON and practically defined OFF examinations were analysed separately.

**Results:** First OFF occurred in 452 participants (62.5%). There was no evidence that the total-score slope changed after first OFF (ON +0.30 points/year, p=0.080; OFF +0.10, p=0.51). Each standard deviation of average OFF burden was associated with faster PIGD decline (ON 0.071 points/year, 95% CI 0.033–0.108; OFF 0.095, 0.058–0.133; both p<0.001). In the ON state, early burden preceded later decline, and accumulated burden supported the association. Postural stability and freezing accounted for most of the association.

**Conclusions:** Overall motor decline did not detectably accelerate when OFF periods began. Greater OFF burden was associated with faster decline in balance and freezing, independent of measured markers of disease stage. This should be considered when assessing candidates for device-aided therapy. Trials assessing motor progression should measure OFF burden and prespecify its analysis.

## Introduction

Motor fluctuations become increasingly common as Parkinson’s disease progresses. Across three recent-onset cohorts, OFF periods affected 35% of people 4–6 years after diagnosis and 59% at 8–10 years(1). Over a similar period, MDS-UPDRS Part III scores increased approximately linearly in the Parkinson’s Precision Medicine Initiative (PPMI)(2). However, levodopa complicates the interpretation of this decline. Its long-duration response builds up and wears off over days and persists into the practically defined OFF state, slowing the apparent rate of OFF-state progression after treatment is started(3, 4). Loss of the long-duration response has been proposed as a cause of motor fluctuations, but an indirect estimate in PPMI found no decline in this response and no association with the onset of motor complications(5). Whether the rate of motor progression changes once OFF periods begin is unknown.

Fluctuations prompt adjustment or escalation of treatment to reduce OFF time(6), while OFF time of at least two hours per day forms part of the 5-2-1 criteria used to identify potential candidates for device-aided therapy(7, 8). Motor progression is also a common outcome in disease-modification trials, including the phase 2b trial of prasinezumab, which assessed MDS-UPDRS Part III in the practically defined OFF state(9). Trials in early Parkinson’s disease (PD) that run for several years will often overlap with fluctuation onset and the treatment changes that follow. If fluctuation onset alters the measured rate of motor decline, an intervention that delays fluctuations could appear to slow progression without modifying the underlying disease.

People with PD increasingly prioritise difficulties with walking, balance and freezing as the condition advances(10), and freezing of gait predicts falls(11). These features respond less well to levodopa than other motor signs(12), and freezing frequently accompanies motor fluctuations(13). Mobility may also influence their progression: higher sustained physical activity has been associated with slower decline in postural and gait function in PD(14), while even short periods of inactivity reduce postural control and walking speed in older adults(15). Recurrent reductions in mobility during OFF periods could therefore contribute, either directly or indirectly, to the progression of gait and balance impairment. Such changes may not be apparent in the total MDS-UPDRS Part III score, in which postural stability, gait, freezing and arising from a chair account for only four of 33 items.

We therefore examined the relationship between motor fluctuations and motor progression in early PD using PPMI data, analysing ON and practically defined OFF examinations separately. Our primary objective was to determine whether the rate of progression in total MDS-UPDRS Part III and postural instability and gait difficulty (PIGD) scores changed after the first report of OFF periods. Our secondary objective was to determine whether greater OFF burden, averaged after first OFF or accumulated over time, was associated with faster progression independent of disease duration, dopamine-transporter binding and non-motor features. Exploratory analyses examined which PIGD items accounted for any association, and the relationship of OFF burden to daily function.

## Methods

### Participants and data

PPMI is an international, multicentre observational study that enrols people with recently diagnosed PD before they start dopaminergic treatment (ClinicalTrials.gov NCT01141023)(16). Data were downloaded on 6 April 2026. Each participating site obtained ethics committee approval, and all participants provided written informed consent.

We studied the sporadic PD subgroup, defined by PPMI as participants negative for the tested GBA1, LRRK2, SNCA and PRKN variants. For this analysis, we included participants with at least three MDS-UPDRS Part III examinations in the ON or untreated state, at least one MDS-UPDRS Part IV assessment, and a baseline putamen striatal binding ratio (SBR) from dopamine-transporter SPECT. Follow-up was censored at the start of device-aided therapy because this can alter both OFF time and motor scores. Cohort derivation is shown in Figure 1 (Supplementary Methods S1).

**Figure 1.**
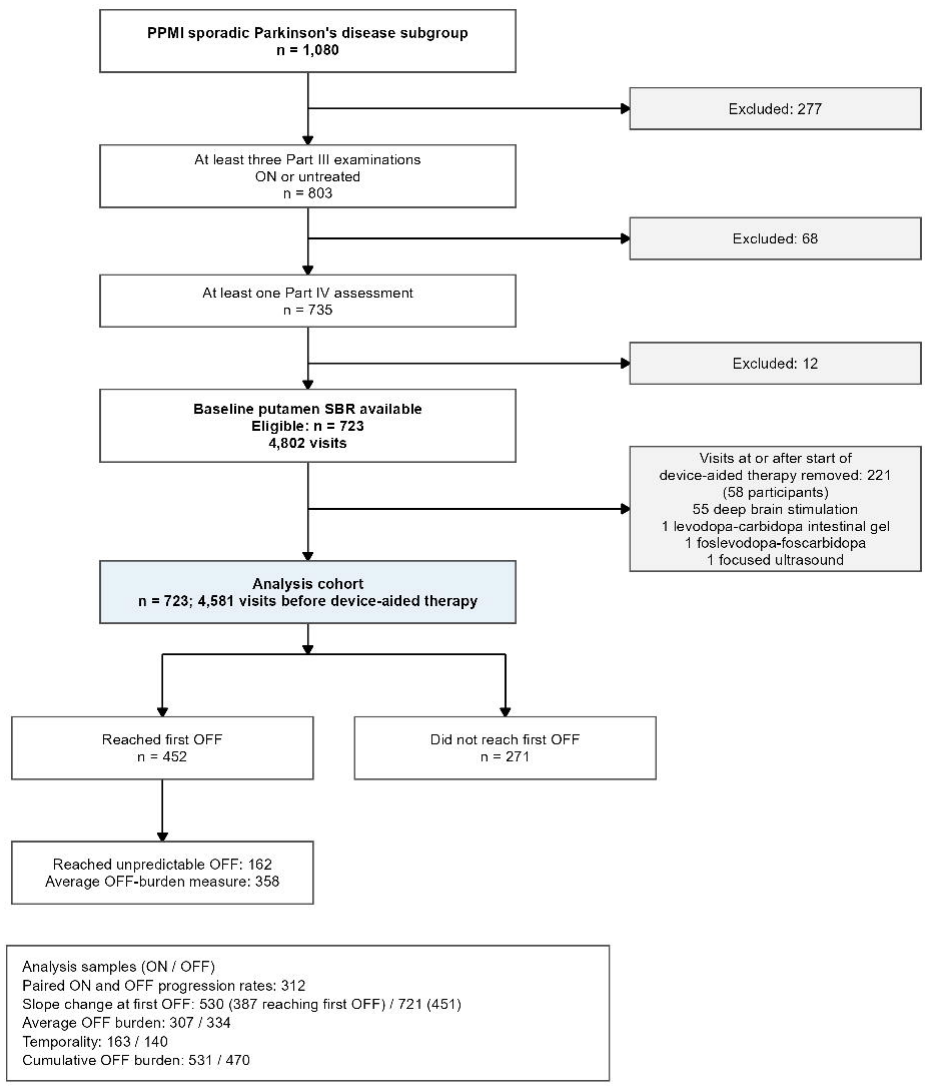
Derivation of the analysis cohort. Participants and visits from the PPMI sporadic Parkinson’s disease subgroup retained at each step, and the numbers contributing ON and OFF examinations to each analysis. SBR, striatal binding ratio.

### Examinations and medication state

Each MDS-UPDRS Part III examination was analysed in the medication state in which it was performed. Treated participants attended without recently taking dopaminergic medication and were examined in the OFF and ON states, as determined by the examiner from their response to treatment. We refer to the OFF examination as practically defined OFF. Treatment start was the first visit at which dopaminergic treatment was recorded or the levodopa-equivalent daily dose (LEDD) was above zero.

ON and OFF examinations were analysed as separate series. The ON series included treated ON examinations from 12 months after treatment start, excluding initial dose titration. The OFF series included practically defined OFF examinations and untreated examinations before treatment. Analyses of concurrent and accumulated OFF burden included treated OFF examinations only, because OFF burden cannot accrue before treatment. Supplementary Methods S2 lists the examinations included in each analysis.

### Fluctuation measures

Motor fluctuations were assessed with MDS-UPDRS Part IV at each visit before device-aided therapy. We examined two exposures: fluctuation onset and OFF burden (Supplementary Methods S3; Table SM2).

#### Fluctuation onset

First OFF was the first visit at which item 4.3, time spent in the OFF state, was above zero. Unpredictable OFF, a marker of more severe fluctuations, was the first visit with reported OFF time and an item 4.5 score, complexity of motor fluctuations, of 2 or more.

#### OFF burden

At each visit, item 4.3 and 4.4 (functional impact of fluctuations) were summed to produce an OFF-burden score from 0 to 8. We combined these items because time spent OFF does not capture how disabling the periods are. Burden was summarised in three ways:

1. Average burden was the mean score at visits after first OFF among participants who reached this milestone.
2. Cumulative burden integrated the score over time in burden-years, analogous to cumulative drug exposure in pharmacoepidemiology(17), with one burden-year equivalent to one year at a score of 1. At each examination, burden was accumulated only to the preceding Part IV assessment, preventing the current rating from contributing to its own outcome.
3. Concurrent burden was the score at the same or the previous visit. It was used only in exploratory analyses of motor scores and daily function.

### Outcomes

Two scores were derived from each MDS-UPDRS Part III examination. The total score was the sum of all 33 items (range 0–132). The postural instability and gait difficulty (PIGD) score comprised the examination items of the MDS-UPDRS PIGD score, 3.10 (gait), 3.11 (freezing of gait) and 3.12 (postural stability)(18), together with 3.9 (arising from chair; range 0 to 16). The patient-reported items 2.12 and 2.13 were not used, because Part II is not rated separately in each medication state.

In exploratory analyses, the four PIGD items and the PIGD score excluding freezing were analysed separately. Tremor, rigidity, bradykinesia and axial scores were included for context (Supplementary Table S1). Daily function was assessed using the MDS-UPDRS Part II total and the Modified Schwab and England scale.

### Covariates and markers of disease stage

Models adjusted for baseline age, sex, disease duration at enrolment, and putamen SBR. The fluctuation-onset and cumulative-burden analyses also modelled the expected relationship between motor scores and disease duration (see Statistical analysis).

Greater OFF burden and faster motor decline could both reflect more advanced disease. Average-burden models therefore included disease duration at first OFF and baseline putamen SBR as markers of disease stage, replacing the corresponding enrolment measures. Each marker was allowed to modify the rate of decline after first OFF, so that the association with OFF burden was estimated after accounting for disease stage. A further model added five non-motor markers of more widespread disease: the Montreal Cognitive Assessment (MoCA), the Scales for Outcomes in PD–Autonomic Dysfunction (SCOPA-AUT), the presence of probable REM sleep behaviour disorder (RBD), MDS-UPDRS Part I, and orthostatic hypotension (Table 1). Each was entered as its baseline value and mean after first OFF. Because increases in LEDD may result from worsening fluctuations, LEDD was included only in a sensitivity analysis.

**Table 1.**
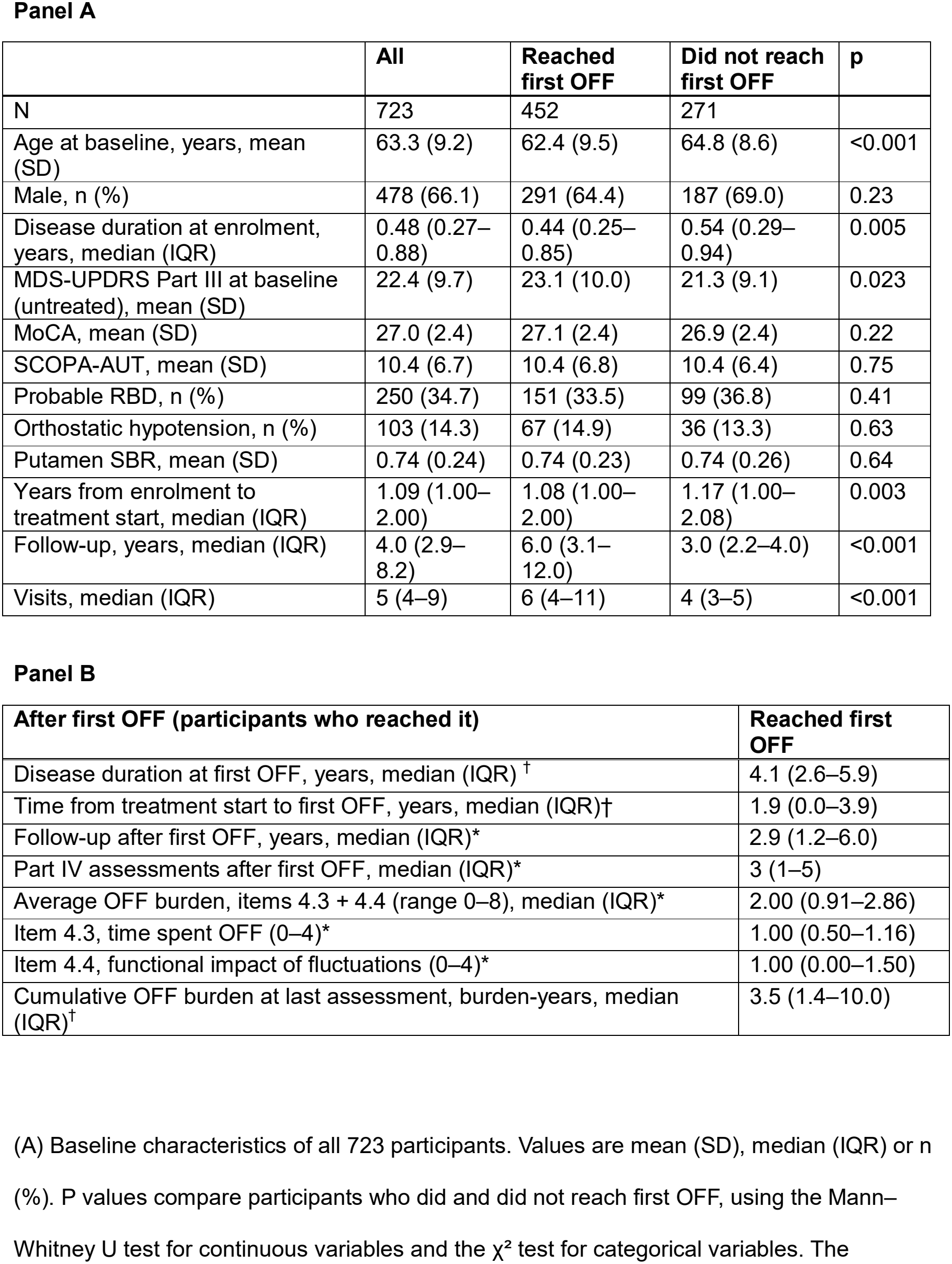
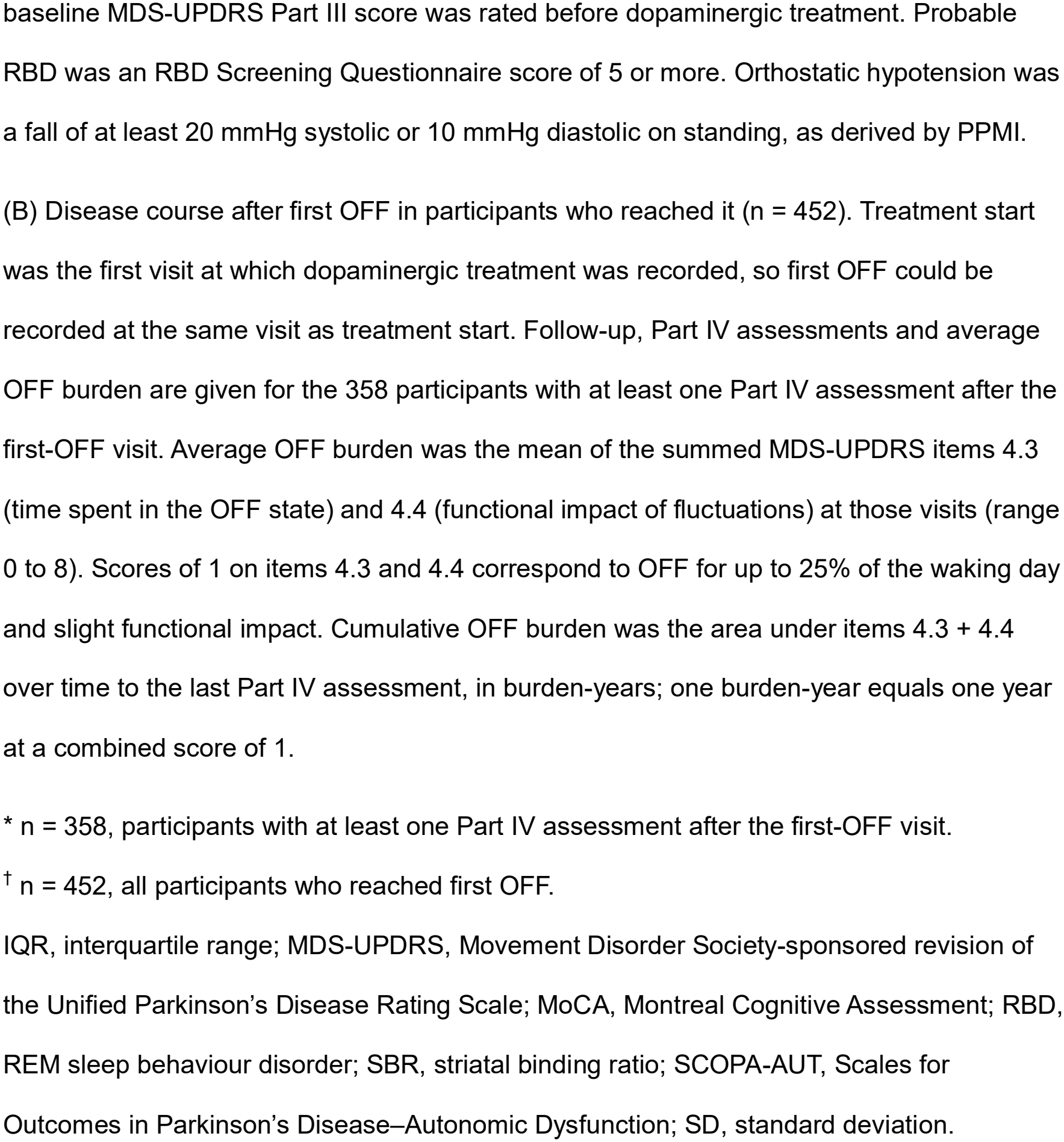
Participant characteristics (A) at baseline by whether participants reached first OFF and (B) after first OFF.

| **Panel A** |  |  |  |  |
| **** | **All** | **Reached first OFF** | **Did not reach first OFF** | **p** |
|---|---|---|---|---|
| N | 723 | 452 | 271 |  |
| Age at baseline, years, mean (SD) | 63.3 (9.2) | 62.4 (9.5) | 64.8 (8.6) | <0.001 |
| Male, n (%) | 478 (66.1) | 291 (64.4) | 187 (69.0) | 0.23 |
| Disease duration at enrolment, years, median (IQR) | 0.48 (0.27–0.88) | 0.44 (0.25–0.85) | 0.54 (0.29–0.94) | 0.005 |
| MDS-UPDRS Part III at baseline (untreated), mean (SD) | 22.4 (9.7) | 23.1 (10.0) | 21.3 (9.1) | 0.023 |
| MoCA, mean (SD) | 27.0 (2.4) | 27.1 (2.4) | 26.9 (2.4) | 0.22 |
| SCOPA-AUT, mean (SD) | 10.4 (6.7) | 10.4 (6.8) | 10.4 (6.4) | 0.75 |
| Probable RBD, n (%) | 250 (34.7) | 151 (33.5) | 99 (36.8) | 0.41 |
| Orthostatic hypotension, n (%) | 103 (14.3) | 67 (14.9) | 36 (13.3) | 0.63 |
| Putamen SBR, mean (SD) | 0.74 (0.24) | 0.74 (0.23) | 0.74 (0.26) | 0.64 |
| Years from enrolment to treatment start, median (IQR) | 1.09 (1.00–2.00) | 1.08 (1.00–2.00) | 1.17 (1.00–2.08) | 0.003 |
| Follow-up, years, median (IQR) | 4.0 (2.9–8.2) | 6.0 (3.1–12.0) | 3.0 (2.2–4.0) | <0.001 |
| Visits, median (IQR) | 5 (4–9) | 6 (4–11) | 4 (3–5) | <0.001 |
| **Panel B** |  |  |  |  |
| **After first OFF (participants who reached it)** | **Reached first OFF** |  |  |  |
| Disease duration at first OFF, years, median (IQR)<sup>†</sup> | 4.1 (2.6–5.9) |  |  |  |
| Time from treatment start to first OFF, years, median (IQR)† | 1.9 (0.0–3.9) |  |  |  |
| Follow-up after first OFF, years, median (IQR)* | 2.9 (1.2–6.0) |  |  |  |
| Part IV assessments after first OFF, median (IQR)* | 3 (1–5) |  |  |  |
| Average OFF burden, items 4.3 + 4.4 (range 0–8), median (IQR)* | 2.00 (0.91–2.86) |  |  |  |
| Item 4.3, time spent OFF (0–4)* | 1.00 (0.50–1.16) |  |  |  |
| Item 4.4, functional impact of fluctuations (0–4)* | 1.00 (0.00–1.50) |  |  |  |
| Cumulative OFF burden at last assessment, burden-years, median (IQR)<sup>†</sup> | 3.5 (1.4–10.0) |  |  |  |

(A) Baseline characteristics of all 723 participants. Values are mean (SD), median (IQR) or n (%). P values compare participants who did and did not reach first OFF, using the Mann–Whitney U test for continuous variables and the χ<sup>2</sup> test for categorical variables. The baseline MDS-UPDRS Part III score was rated before dopaminergic treatment. Probable RBD was an RBD Screening Questionnaire score of 5 or more. Orthostatic hypotension was a fall of at least 20 mmHg systolic or 10 mmHg diastolic on standing, as derived by PPMI.
(B) Disease course after first OFF in participants who reached it (n = 452). Treatment start was the first visit at which dopaminergic treatment was recorded, so first OFF could be recorded at the same visit as treatment start. Follow-up, Part IV assessments and average OFF burden are given for the 358 participants with at least one Part IV assessment after the first-OFF visit. Average OFF burden was the mean of the summed MDS-UPDRS items 4.3 (time spent in the OFF state) and 4.4 (functional impact of fluctuations) at those visits (range 0 to 8). Scores of 1 on items 4.3 and 4.4 correspond to OFF for up to 25% of the waking day and slight functional impact. Cumulative OFF burden was the area under items 4.3 + 4.4 over time to the last Part IV assessment, in burden-years; one burden-year equals one year at a combined score of 1.
\* n = 358, participants with at least one Part IV assessment after the first-OFF visit.
<sup>†</sup> n = 452, all participants who reached first OFF.
IQR, interquartile range; MDS-UPDRS, Movement Disorder Society-sponsored revision of the Unified Parkinson’s Disease Rating Scale; MoCA, Montreal Cognitive Assessment; RBD, REM sleep behaviour disorder; SBR, striatal binding ratio; SCOPA-AUT, Scales for Outcomes in Parkinson’s Disease–Autonomic Dysfunction; SD, standard deviation.

### Statistical analysis

Linear mixed models were fitted in R version 4.5.3. Full model specifications, sensitivity analyses and code are provided in Supplementary Methods S5–S9 (Zenodo, https://doi.org/10.5281/zenodo.24529694).

For fluctuation onset, we estimated annual progression from treatment start and tested whether the slope changed after first OFF, beyond the expected nonlinear relationship with disease duration modelled using splines. Models were fitted with and without person-specific disease-duration slopes and repeated using unpredictable OFF as the milestone. We also estimated changes in ON and OFF scores and LEDD at first OFF relative to each participant’s own trajectory.

For average burden, we estimated the additional annual progression after first OFF per SD increase in burden, adjusting for the effects of both disease-stage markers on progression. Temporal order was examined by relating burden during the first 1.5 years after first OFF to subsequent progression. For cumulative burden, we estimated the difference in motor score per burden-year, beyond the expected course with disease duration and each participant’s underlying rate of progression.

Exploratory analyses repeated the burden models for individual PIGD items and other motor domains. We also examined associations of same-visit and previous-visit OFF burden with motor scores and daily function, and of cumulative burden with daily function. Sensitivity analyses included matched comparisons and imputation of missing OFF examinations (Supplementary Table S2; Supplementary Methods S6–S8).

## Results

### Study population

Of 1,080 participants with sporadic PD, 723 met the eligibility criteria (Figure 1) and contributed 4,581 visits before the initiation of device-aided therapy. Over a median follow-up of 4.0 years (IQR 2.9–8.2), 452 participants (62.5%) reached first OFF, at a median disease duration of 4.1 years (IQR 2.6–5.9).

Participants who reached first OFF were younger at baseline than those who did not (62.4 vs 64.8 years, p<0.001), had slightly higher untreated MDS-UPDRS Part III scores (23.1 vs 21.3, p=0.023), and were followed for longer (median 6.0 vs 3.0 years, p<0.001). Baseline cognition, autonomic symptoms, probable RBD, orthostatic hypotension and putamen SBR did not differ between the groups (Table 1).

### Motor decline at first OFF

There was no evidence that motor decline accelerated after first OFF. From treatment initiation, the ON total score increased by 0.94 points per year (95% CI 0.70–1.17), while the practically defined OFF score increased by 1.90 points per year (95% CI 1.64–2.16; Table 2). After accounting for disease duration, there was no significant change in the rate of total-score progression following first OFF in either the ON state (+0.30 points per year, p=0.080) or the OFF state (+0.10 points per year, p=0.51); the upper 95% confidence limits were 0.64 and 0.40 points per year. There was evidence of a small increase in the PIGD slope with a random intercept (+0.08 points per year in both states, p≤0.014), but this did not persist when person-specific progression slopes for disease duration were included (both p≥0.83). Findings were similar at the onset of unpredictable OFF (Supplementary Table S2).

**Table 2.** Motor decline at first OFF and its association with OFF burden.

| **Panel A** |  |  |  |  |
|  | **ON: estimate (95% CI)** | **p** | **OFF: estimate (95% CI)** | **p** |
|---|---|---|---|---|
| *Progression from treatment start, points/year (paired, n = 312)* |  |  |  |  |
| Total score | 0.94 (0.70 to 1.17) | <0.001 | 1.90 (1.64 to 2.16) | <0.001 |
| OFF−ON difference | 0.85 (0.70 to 1.00), p < 0.001 |  |  |  |
| *Change in slope after first OFF, points/year (n = 530–531 / 721; 387 / 451 reaching first OFF)* |  |  |  |  |
| Total, random intercept | 0.30 (−0.04 to 0.64) | 0.08 | 0.10 (−0.20 to 0.40) | 0.51 |
| Total, person-specific duration slopes | 0.09 (−0.38 to 0.55) | 0.71 | 0.19 (−0.28 to 0.65) | 0.43 |
| PIGD, random intercept | 0.077 (0.016 to 0.139) | 0.014 | 0.079 (0.030 to 0.127) | 0.002 |
| PIGD, person-specific duration slopes | −0.010 (−0.109 to 0.089) | 0.85 | 0.009 (−0.071 to 0.089) | 0.83 |
| *Treatment response at first OFF* |  |  |  |  |
| Total score, level change, points (387 / 451 reaching first OFF) | −2.24 (−3.50 to −0.98) | <0.001 | −0.34 (−1.46 to 0.79) | 0.56 |
| OFF−ON difference, level change, points (611;402 reaching first OFF) | 2.83 (1.95 to 3.71), p < 0.001 |  |  |  |
| LEDD, mg/day (n = 714) | 108 (79 to 137), p < 0.001 |  |  |  |
| **Panel B** |  |  |  |  |
|  | **ON: estimate (95% CI)** | **p** | **OFF: estimate (95% CI)** | **p** |
| *Average burden after first OFF, points/year per SD (n = 307 / 334)* |  |  |  |  |
| PIGD | 0.071 (0.033 to 0.108) | <0.001 | 0.095 (0.058 to 0.133) | <0.001 |
| PIGD, + non-motor features | 0.078 (0.038 to 0.119) | <0.001 | 0.103 (0.064 to 0.142) | <0.001 |
| Total score | −0.078 (−0.274 to 0.119) | 0.44 | 0.406 (0.193 to 0.619) | <0.001 |
| Total score, + non-motor features | −0.151 (−0.369 to 0.066) | 0.17 | 0.336 (0.106 to 0.567) | 0.004 |
| *Cumulative burden, points per burden-year (n = 530–531 / 469–470)* |  |  |  |  |
| PIGD | 0.045 (0.005 to 0.085) | 0.027 | 0.043 (−0.003 to 0.088) | 0.065 |
| Total score | 0.047 (−0.139 to 0.233) | 0.62 | 0.225 (0.004 to 0.447) | 0.047 |

(A) Progression rates are the annual change from treatment start in participants with paired ON and OFF examinations (random intercepts and slopes). Changes in slope are the change in annual slope after first OFF beyond a natural cubic spline of disease duration, adjusted for baseline age, sex, disease duration at enrolment and putamen SBR. Each was fitted with a random intercept and again with person-specific slopes for disease duration, and p values are from likelihood-ratio tests. Level changes are the change in score after first OFF relative to each participant’s own trajectory. OFF−ON level changes are from visits with both examinations.
(B) Average burden estimates are the additional annual change after first OFF per SD of average burden across examinations (ON 1.31; OFF 1.34) after first OFF, among participants who reached it. Lower baseline putamen SBR and disease duration at first OFF competed for the same slope, with adjustment for age and sex. “+ non-motor features” adds MoCA, SCOPA-AUT, probable RBD, MDS-UPDRS Part I and orthostatic hypotension, each at baseline and averaged after first OFF. Cumulative burden estimates are the difference in score per burden-year accumulated up to the previous Part IV assessment, beyond a disease-duration spline and person-specific slopes for disease duration, at treated visits from 12 months after treatment start. OFF denotes practically defined OFF or untreated examinations (cumulative burden: treated OFF examinations only). n is ON / OFF. Positive values indicate worsening. P values other than for changes in slope are from t tests with Satterthwaite degrees of freedom.
CI, confidence interval; LEDD, levodopa-equivalent daily dose; MDS-UPDRS, Movement Disorder Society-sponsored revision of the Unified Parkinson’s Disease Rating Scale; MoCA, Montreal Cognitive Assessment; PIGD, postural instability and gait difficulty (items 3.9–3.12); RBD, REM sleep behaviour disorder; SBR, striatal binding ratio; SCOPA-AUT, Scales for Outcomes in Parkinson’s Disease–Autonomic Dysfunction; SD, standard deviation.

Participants who reached first OFF already had higher motor scores than matched participants who had not yet reached this milestone (Supplementary Table S3; Supplementary Figure S1). First OFF was also accompanied by treatment escalation: LEDD increased by 108 mg/day (95% CI 79–137), and the ON score fell by 2.24 points relative to each participant’s expected trajectory (95% CI −3.50 to −0.98), while the OFF score did not change (Figure 2).

**Figure 2.**
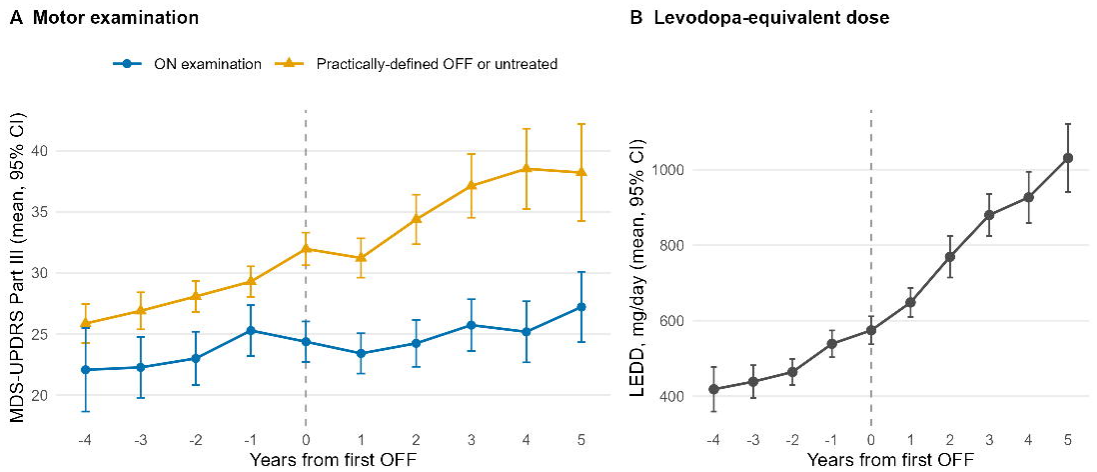
Motor scores and levodopa-equivalent daily dose around first OFF. (A) Mean MDS-UPDRS Part III total score in ON (circles) and practically defined OFF or untreated (triangles) examinations. (B) Mean dose. Bars, 95% CIs; dashed line, first OFF.

### OFF burden and PIGD decline

Greater OFF burden was associated with faster PIGD decline after first OFF. Each SD increase in average burden was associated with an additional 0.071 points per year of ON-state PIGD progression (95% CI 0.033–0.108) and 0.095 points per year of OFF-state progression (95% CI 0.058–0.133; both p<0.001). These effects were equivalent to approximately one-third to one-half of the PIGD progression rate before first OFF (Table 2). OFF burden correlated only weakly with disease duration at first OFF (r=0.12) and putamen SBR (r=−0.10). Neither marker was associated with PIGD progression, and adjustment for five non-motor features did not attenuate the association with burden (ON 0.078; OFF 0.103 points per year per SD; both p<0.001). Estimates were similar with alternative burden definitions, adjustments and examination subsets (Supplementary Table S2D).

The association persisted after adjustment for each participant’s PIGD score at first OFF (ON 0.060, p=0.003; OFF 0.086, p<0.001) and held on a log scale in the OFF state (p=0.003) but not the ON state (p=0.41). In the ON state, greater burden during the first 1.5 years after first OFF preceded faster PIGD decline thereafter (0.143 points per year per SD, 95% CI 0.082–0.204; p<0.001), although this temporal association was not present in the OFF state (p=0.40). Across all participants, each burden-year of accumulated OFF burden was associated with a 0.045-point higher ON-state PIGD score (95% CI 0.005–0.085; p=0.027), beyond disease duration and each participant’s underlying rate of progression. The corresponding OFF-state estimate was similar but did not reach statistical significance (0.043, 95% CI −0.003 to 0.088; p=0.065). For the total motor score, greater burden was associated with faster progression in the OFF state only, both for average burden (0.41 points per year per SD, p<0.001) and cumulative burden (0.23 points per burden-year, p=0.047).

### Balance and freezing

Postural stability and freezing of gait accounted for most of the association between OFF burden and PIGD progression (Figure 3; Supplementary Table S4). Each SD increase in average burden was associated with an additional 0.037 points per year of decline in ON-state postural stability (95% CI 0.022–0.052) and 0.024 points per year in the OFF state (95% CI 0.009–0.039). For freezing of gait, the corresponding estimates were 0.024 points per year in the ON state (95% CI 0.014–0.033) and 0.026 points per year in the OFF state (95% CI 0.016–0.036; all p≤0.002; Supplementary Figure S2). These effects represented 62%–114% of the progression rate for each item before first OFF.

**Figure 3.**
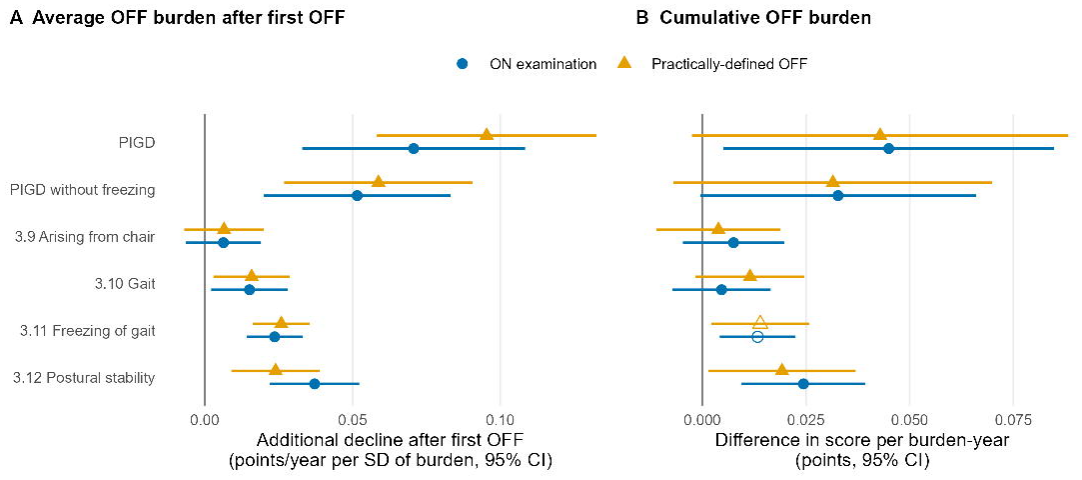
OFF burden and decline in the PIGD score and its items. (A) Additional annual change per SD of average burden. (B) Difference per burden-year of cumulative burden. Circles, ON; triangles, OFF; bars, 95% CIs; open symbols, simpler adjustment.

Both items were also associated with cumulative OFF burden in each treatment state; freezing was too rarely present to estimate person-specific slopes, so its cumulative estimates rest on a simpler adjustment. In ordinal models, the cumulative associations held in the ON state (postural stability OR 1.11 per burden-year, p<0.001; freezing OR 1.10, p=0.002) but not the OFF state, and those with average burden were in the same direction but not significant (Supplementary Table S2). The association between average burden and PIGD progression remained after freezing was excluded from the score (ON 0.052 points per year per SD, p=0.001; OFF 0.059, p<0.001).

Gait had a small association with average burden in both states but was not associated with cumulative burden. Arising from a chair was associated with neither measure. Among the other motor domains, the axial score was associated with burden in both treatment states, whereas bradykinesia was not. Tremor and rigidity showed inconsistent associations in opposite directions between the ON and OFF states (Supplementary Table S4).

### Concurrent OFF burden and daily function

Higher OFF burden was associated with poorer daily function at the same visit: within participants, each one-point increase above their usual OFF-burden score was associated with a 0.48-point higher MDS-UPDRS Part II score (95% CI 0.34–0.63) and a 0.65-percentage-point lower Schwab and England score (95% CI 0.36–0.94; both p<0.001). Burden at the previous visit was not associated with the subsequent Part II score (p=0.90), although a smaller association with Schwab and England remained (p=0.010). Accumulated burden was associated with neither measure (p=0.39 and p=0.17). Motor examination scores were also less strongly related to previous-visit than same-visit burden (Supplementary Table S5).

### Sensitivity analyses and missing OFF examinations

The absence of accelerated total motor progression after first OFF was consistent across model-based sensitivity analyses, except in a piecewise model without a disease-duration spline, which showed a small increase in the ON-state slope (+0.43 points per year, 95% CI 0.10–0.75; p=0.011; Supplementary Table S2). In matched analyses, progression after first OFF was faster only for ON-state PIGD and the OFF-state total score when participants were compared with controls censored at their own first OFF; neither difference was present when controls were followed throughout (Supplementary Table S3). OFF examinations were available at 2,235 of 3,266 treated visits (68.4%) and were less likely to be completed at visits with higher ON-state motor scores (OR 0.38 per SD, 95% CI 0.31–0.47). Accounting for missing OFF examinations increased the estimated rate of OFF-state progression from 1.79 to 1.94 points per year overall and from 1.63 to 1.93 points per year after first OFF (Supplementary Table S6).

## Discussion

In 723 participants with early PD, there was no evidence of accelerated overall motor progression after first OFF in either the ON or practically defined OFF state. Greater OFF burden after fluctuations began was, however, associated with faster PIGD progression in both states, independent of measured markers of disease stage and non-motor features. The association was concentrated in postural stability and freezing of gait. These findings distinguish fluctuation onset, which appears primarily to be a treatment milestone, from OFF burden, which may mark a greater risk of mobility decline.

The absence of accelerated progression after first OFF may reflect treatment escalation superimposed on continuing motor decline. At first OFF, LEDD increased by approximately 108 mg/day and the ON score improved relative to each participant’s trajectory, while the practically defined OFF score did not change. Practically defined OFF retains the long-duration response to levodopa; in a previous PPMI analysis, this response remained stable over up to 10 years and was unrelated to the onset of motor complications(5). Treatment escalation therefore appears to have widened the difference between ON and OFF scores, without changing the trajectory of the OFF score. An apparent increase in ON-state progression was seen only when disease duration was modelled linearly, indicating non-linear progression rather than a change at first OFF.

The association with OFF burden was concentrated in postural stability and freezing of gait, with a smaller association for gait and none for arising from a chair or bradykinesia. This pattern would fit the poor levodopa response of these features(12). It was not explained solely by the inclusion of freezing within the PIGD score. Motor fluctuations and freezing frequently coexist and may predict one another(13, 19); our findings add that greater OFF burden is linked to faster deterioration in both postural stability and freezing. The PIGD subtype in PPMI did not progress faster(20), whereas OFF burden was associated with faster decline in these items. This specificity argues against OFF burden simply marking faster global motor decline, although it does not establish causality.

Several mechanisms could explain this association. Greater OFF burden may mark more widespread disease affecting the non-dopaminergic systems involved in gait and postural control, including cholinergic pathways linked to falls and freezing(21). However, the association persisted after adjustment for disease-stage markers and five non-motor features, although these are imperfect markers of extranigral disease, and dopamine-transporter imaging does not index cholinergic or other non-dopaminergic degeneration. Alternatively, repeated periods of impaired mobility during OFF may lead to fear of falling, activity avoidance(22) and loss of physical capacity or compensatory strategies(14). Arising from a chair depends partly on leg strength and worsened faster than postural stability or freezing before first OFF, yet it was not associated with burden. If deconditioning contributes, this pattern would be more consistent with loss of practised balance and walking skills than with loss of muscle strength, although neither was measured. The findings cannot determine whether OFF burden contributes to mobility decline or is an early marker of the processes causing it.

These findings suggest that OFF burden has relevance beyond its immediate effect on symptoms. Although greater burden coincided with poorer daily function, accumulated burden was not associated with longitudinal functional decline. Clinicians should nevertheless be aware that patients with greater OFF burden may experience faster decline in balance and freezing, which may warrant closer assessment of falls and activity levels alongside treatment to reduce OFF time. This is particularly relevant to device-aided therapy, which is offered mainly to people with troublesome fluctuations(7). In PPMI, a higher baseline PIGD score also predicted earlier progression to device-aided therapy(23). Worsening gait and balance after subthalamic stimulation is a recognised concern and has been attributed partly to stimulation itself(24). However, because patients selected for surgery are likely to have a high OFF burden, some of this decline may reflect the faster progression of these features associated with greater OFF burden, rather than an effect of stimulation alone.

These findings also have implications for trials with motor endpoints. Treatment changes around first OFF can alter ON scores and mask or mimic changes in progression. OFF examinations were less often completed when ON scores were worse, and ignoring missing examinations underestimated OFF-state progression, particularly after first OFF. Total motor scores may also dilute changes in postural stability and freezing, while daily-function scores may reflect current OFF control as well as progression. In the OFF state, greater burden was also associated with faster total-score progression, so differences in OFF burden between trial arms could bias practically defined OFF endpoints. Trials should therefore record medication state, treatment changes and OFF burden longitudinally, minimise missing OFF assessments, and prespecify mobility-specific outcomes or sensitivity analyses where appropriate. The burden measures used here need only repeated Part IV ratings, so they can be applied in other cohorts and trials (Supplementary Methods S3).

This study has several limitations. Its observational design cannot establish direction or exclude residual confounding: worsening balance and freezing may increase reported OFF burden, although early burden preceded later ON-state PIGD decline. OFF burden was derived from two ordinal MDS-UPDRS Part IV items; diaries or wearable measures could provide more precise estimates. Missing OFF examinations were imputed under a missing-at-random assumption, and progression may remain underestimated if missingness depended on unmeasured factors. Medication adjustment was limited to LEDD, leaving possible confounding by treatment type. Same-visit Part II and Part IV ratings may have inflated their association. Absolute effects were modest, falls and quality of life were not assessed, and the younger, less severely affected PPMI cohort may not represent routine clinical populations.

In early PD, we found no evidence that first OFF marked an acceleration in overall motor progression. Greater OFF burden was, however, associated with faster deterioration in postural stability and freezing of gait. People with greater OFF burden may therefore be at higher risk of mobility decline, and OFF burden provides important context when interpreting longitudinal gait and balance outcomes, including after device-aided therapy. Whether reducing OFF burden can alter this trajectory requires prospective study.

## Data Availability

PPMI data are available to qualified researchers through www.ppmi-info.org under the PPMI Data Use Agreement and cannot be shared by the authors. Data were downloaded on 6 April 2026. The analysis code, with its run order and expected outputs, is available on Zenodo (https://doi.org/10.5281/zenodo.24529694).

## Acknowledgements

We thank all participants and investigators of the Parkinson’s Progression Markers Initiative (PPMI). This work was supported by the Clinical Ageing Research Unit, Newcastle University, and the Newcastle upon Tyne Hospitals NHS Foundation Trust.

Data used in the preparation of this article was obtained on 2026-04-06 from the Parkinson’s Progression Markers Initiative (PPMI) database (www.ppmi-info.org/access-data-specimens/download-data), RRID:SCR_006431. For up-to-date information on the study, visit www.ppmi-info.org. This analysis used data openly available from PPMI.

The PPMI study protocols are available at www.ppmi-info.org/study-design/research-documents-and-sops.

PPMI – a public-private partnership – is funded by the Michael J. Fox Foundation for Parkinson’s Research and funding partners, including AbbVie, Alamar Biosciences, Aligning Science Across Parkinson’s (ASAP), Arrowhead Pharma, Arvinas, AskBio, BIAL, BioArctic, Biohaven, BlueRock Therapeutics, Bristol Myers Squibb, Calico Labs, Capsida Biotherapeutics, Critical Path Institute, DaCapo Brainscience, Denali, Edmond J. Safra Foundation, Eli Lilly, Gain Therapeutics, GE Healthcare, Genentech, GSK, Insitro, Johnson & Johnson Innovative Medicine, Lundbeck, Merck, Neumora, Neuron23, Novartis, Olink, Regeneron, Roche, Sanofi, Tenvie, UCB, Vanqua Bio, Voyager Therapeutics, The Weston Family Foundation.

Open access publication of this article was funded by Aligning Science Across Parkinson’s (ASAP) through PPMI.

## Use of Artificial Intelligence

An artificial intelligence large language model (Claude, Anthropic) was used to assist with manuscript readability and presentation, and with writing analysis code. All code was reviewed and verified by the authors. All analytical decisions, scientific interpretation and final content were determined by the authors, who take full responsibility for the work.

## Data Availability Statement

PPMI data are available to qualified researchers through www.ppmi-info.org under the PPMI data use agreement and cannot be shared by the authors. The analysis code, with its run order and expected outputs, is available on Zenodo (https://doi.org/10.5281/zenodo.24529694).

## Authors’ Roles

**D.L.:** Study conception and design, research execution and data collection, data analysis, drafting of the initial manuscript, and editing the final version.

**S.S.:** Research execution (data collection) and editing the final version of the manuscript.

**R.I.:** Research execution (data collection) and editing the final version of the manuscript.

**V.F.:** Research execution (data collection) and editing the final version of the manuscript.

**D.G.:** Research execution (data collection) and editing the final version of the manuscript.

**M.R.B.:** Editing the final version of the manuscript.

**N.P.:** Study conception and design, research execution (data collection), and editing the final version of the manuscript.

### Financial disclosures of all authors (for the preceding 12 months)

David Ledingham

•**Stock Ownership in medically-related fields:** None

•**Intellectual Property Rights:** None

•**Consultancies:** Bial, AbbVie

•**Expert Testimony:** None

•**Advisory Boards:** None

•**Employment:** Newcastle Upon Tyne NHS Foundation Trust and Newcastle University

•**Partnerships:** None

•**Inventions:** None

•**Contracts:** None

•**Honoraria:** Bial, Pfizer, Medtronic, AbbVie

•**Royalties:** Oxford University Press

•**Patents:** None

•**Grants:** Medtronic, Roche, Michael J. Fox Foundation, Dystonia Europe

•**Other:** None

Sahana Sathyanarayana

•**Stock Ownership in medically-related fields:** None

•**Intellectual Property Rights:** None

•**Consultancies:** None

•**Expert Testimony:** None

•**Advisory Boards:** None

•**Employment:** Newcastle Upon Tyne NHS Foundation Trust

•**Partnerships:** None

•**Inventions:** None

•**Contracts:** None

•**Honoraria:** None

•**Royalties:** None

•**Patents:** None

•**Grants:** Michael J. Fox Foundation

•**Other:** None

Robyn Iredale

•**Stock Ownership in medically-related fields:** None

•**Intellectual Property Rights:** None

•**Consultancies:** None

•**Expert Testimony:** None

•**Advisory Boards:** None

•**Employment:** Newcastle University and Newcastle Upon Tyne NHS Foundation Trust

•**Partnerships:** None

•**Inventions:** None

•**Contracts:** None

•**Honoraria:** None

•**Royalties:** None

•**Patents:** None

•**Grants:** None

•**Other:** None

Victoria Foster

•**Stock Ownership in medically-related fields:** None

•**Intellectual Property Rights:** None

•**Consultancies:** None

•**Expert Testimony:** None

•**Advisory Boards:** None

•**Employment:** Newcastle Upon Tyne NHS Foundation Trust

•**Partnerships:** None

•**Inventions:** None

•**Contracts:** None

•**Honoraria:** None

•**Royalties:** None

•**Patents:** None

•**Grants:** None

•**Other:** None

Debra Galley

•**Stock Ownership in medically-related fields:** None

•**Intellectual Property Rights:** None

•**Consultancies:** None

•**Expert Testimony:** None

•**Advisory Boards:** None

•**Employment:** Newcastle Upon Tyne NHS Foundation Trust

•**Partnerships:** None

•**Inventions:** None

•**Contracts:** None

•**Honoraria:** None

•**Royalties:** None

•**Patents:** None

•**Grants:** None

•**Other:** None

Mark Baker

•**Stock Ownership in medically-related fields:** None

•**Intellectual Property Rights:** None

•**Consultancies:** None

•**Expert Testimony:** None

•**Advisory Boards:** None

•**Employment:** Newcastle Upon Tyne NHS Foundation Trust and Newcastle University

•**Partnerships:** None

•**Inventions:** None

•**Contracts:** None

•**Honoraria:** None

•**Royalties:** None

•**Patents:** None

•**Grants:** NIHR, LifeArc, MNDA, MyName’5 Doddie Foundation, UKRI EPSRC

•**Other:** None

Nicola Pavese

•**Stock Ownership in medically-related fields:** None

•**Intellectual Property Rights:** None

•**Consultancies:** None

•**Expert Testimony:** None

•**Advisory Boards:** Hoffman-La Roche, Abbvie, Bial, Teva Pharmaceutical, Biohaven, Teitur Trophics

•**Employment:** Newcastle University

•**Partnerships:** None

•**Inventions:** None

•**Contracts:** None

•**Honoraria:** Abbvie, GE Healthcare, Bial

•**Royalties:** None

•**Patents:** None

•**Grants:** Independent Research Fund Denmark, Danish Parkinson’s Disease Association, GE Healthcare, Michael J. Fox Foundation for Parkinson’s Research, F. Hoffman-La Roche Inc.

•**Other:** None

## Supplementary Figure Legends

**Supplementary Figure S1. Motor scores around first OFF in participants reaching first OFF and matched controls.**

Observed mean MDS-UPDRS Part III total and PIGD scores with 95% CIs, by year from the landmark (first OFF, or the matched visit for controls; dashed line), in ON examinations and in practically defined OFF or untreated examinations. Each participant reaching first OFF (filled circles) was matched to up to three participants who had not yet reached it (open circles), on disease duration, time on treatment, baseline age and the preceding score. Controls are shown censored at their own first OFF. Participants reaching first OFF / controls: ON total 177 / 126; ON PIGD 177 / 125; OFF total 388 / 330; OFF PIGD 388 / 340. Points based on fewer than 15 examinations are omitted. Slopes before and after the landmark and the level difference at it, including the comparison with controls followed throughout, are given in Supplementary Table S3.

CI, confidence interval; MDS-UPDRS, Movement Disorder Society-sponsored revision of the Unified Parkinson’s Disease Rating Scale; PIGD, postural instability and gait difficulty.

**Supplementary Figure S2. Predicted change in freezing of gait and postural stability after first OFF by OFF burden.**

Lines show the change in item score from first OFF predicted by the average-burden model (Table 2) at 1 SD below the mean (dotted), at the mean (dashed) and 1 SD above the mean (solid) of OFF burden, with other covariates at their means. Top row: item 3.11 (freezing of gait); bottom row: item 3.12 (postural stability). Left: ON examinations; right: practically defined OFF or untreated examinations. Lines start at zero by construction. Confidence intervals are not shown; estimates are given in Supplementary Table S4.

SD, standard deviation.

## Notes

### Competing Interest Statement

DL has received consultancy fees from Bial; honoraria from Bial, Pfizer and Medtronic; royalties from Oxford University Press; and research grants from Medtronic, Roche and the Michael J. Fox Foundation. SS has received grant support from the Michael J. Fox Foundation. MRB has received grant support from NIHR, LifeArc, MNDA, My Name'5 Doddie Foundation and UKRI EPSRC. NP has served on advisory boards for Hoffmann-La Roche, AbbVie, Bial, Teva Pharmaceutical, Biohaven and Teitur Trophics; has received honoraria from AbbVie, GE Healthcare and Bial; and has received grants from the Independent Research Fund Denmark, the Danish Parkinson's Disease Association, GE Healthcare, the Michael J. Fox Foundation for Parkinson's Research and F. Hoffmann-La Roche. RI, VF and DG declare no competing interests. None of these relationships relate directly to the work reported in this manuscript.

### Author Declarations

This study is a secondary analysis of de-identified data from the Parkinson's Progression Markers Initiative (PPMI; ClinicalTrials.gov NCT01141023). PPMI was approved by the ethics committee or institutional review board at each participating site, with WCG IRB serving as the central IRB of record since 2022; in the UK, the current protocol received a favourable opinion from the London - City & East Research Ethics Committee (REC reference 20/LO/0900; IRAS ID 285735). All participants gave written informed consent. Data were accessed under the PPMI Data Use Agreement.

