## Supplementary methods for "Greater OFF Burden Is Associated with Faster Decline in Balance and Freezing in Parkinson’s Disease"

### S1. Cohort derivation and visit construction

Of 1,080 participants in the PPMI sporadic Parkinson’s disease subgroup, 803 had at least three MDS-UPDRS Part III examinations in the ON or untreated state, 735 also had at least one MDS-UPDRS Part IV assessment, and 723 had a baseline putamen SBR (Figure 1). Follow-up was censored at device-aided therapy, removing 221 visits from 58 participants: deep brain stimulation, 55; levodopa-carbidopa intestinal gel, 1; foslevodopa-foscarbidopa, 1; and focused ultrasound, 1. Eight participants consequently had fewer than three examinations in the analysis. The final cohort contributed 4,581 visits. Each Part III examination was kept in the medication state in which it was performed. Items rated “unable to rate” were set to missing, and scores were computed only when all their items were present.

### S2. Examinations used in each analysis

ON examinations were included only at visits with a Part IV assessment, ensuring that fluctuation status was known. Disease duration at each visit was calculated as age at the visit minus age at diagnosis. LEDD was taken from the PPMI-derived variable using standard conversion factors(1). The OFF series combined untreated examinations before treatment with practically defined OFF examinations after treatment. Neither carries a short-duration medication effect, although practically defined OFF retains the long-duration levodopa response. We therefore did not compare slopes across treatment initiation. Concurrent- and cumulative-burden analyses included treated OFF examinations from 12 months after treatment start only.

**Table SM1. Examinations used in each analysis.**

| **Analysis** | **ON examinations** | **OFF examinations** | **Participants (ON / OFF)** |
| --- | --- | --- | --- |
| Progression rates from treatment start | Paired with an OFF examination at the same visit, 0–10 years from treatment start (including the first 12 months), at least three paired visits | Paired with ON | 312 |
| Change in slope and level at first OFF | ON series | OFF series, including untreated | 530 / 721 |
| OFF−ON level change | Visits with both examinations | Visits with both examinations | 611 |
| LEDD at first OFF | Treated visits | — | 714 |
| Average burden, including burden before and after first OFF | ON series, participants with average burden | OFF series, including untreated, participants with average burden | 307 / 334 |
| Temporality | As above, at least two examinations after the 1.5-year window | As above | 163 / 140 |
| Cumulative burden; concurrent burden and Part III | ON series | Treated OFF examinations from 12 months after treatment start | 531 / 470 |
| Cumulative and concurrent burden and daily function | One Part II and one Schwab and England rating per treated visit, from 12 months after treatment start | — | 534–544 (by model) |
| Matched comparison | ON series | OFF series, including untreated | Supplementary Table S3 |
| Missing OFF examinations | Treated visits with an ON examination | — | 3,266 visits |

ON series: treated ON examinations from 12 months after treatment start, at visits with a Part IV assessment. OFF series: practically-defined OFF examinations, and untreated examinations before treatment start.

### S3. Fluctuation exposures

##### Source items and the visit OFF-burden score

Item 4.3 rates time spent OFF from 0 to 4, item 4.4 rates the functional impact of fluctuations from 0 to 4, and item 4.5 rates their predictability. The visit OFF-burden score was the sum of items 4.3 and 4.4, provided both were recorded, giving a range of 0–8. Item 4.4 was above zero when item 4.3 was zero at only six treated visits (0.2%). Sensitivity analyses used item 4.3 alone and the sum of items 4.3–4.5.

##### Fluctuation onset

First OFF was the first visit with item 4.3 of 1 or more, among visits with items 4.3, 4.4 and 4.5 all recorded.

Unpredictable OFF was the first visit with item 4.3 ≥1 and item 4.5 ≥2, indicating that OFF periods were predictable no more than 75% of the time.

Participants who did not reach a milestone contributed all their follow-up to the period before it.

##### Average burden

Average burden was the mean visit OFF-burden score after the first-OFF visit among participants who reached first OFF. The first-OFF visit was excluded because it was selected for having item 4.3 ≥1. Average burden therefore reflects whether OFF persisted after onset: participants whose OFF resolved scored close to zero. Participants whose first OFF occurred at their final Part IV assessment had no average-burden value. Average burden entered each model as one participant-level value and was standardised across the examinations in each analysis sample (SD 1.31–1.34 points; 1.40 across participants). Because average burden and progression were measured over the same period, a separate analysis related mean burden during the first 1.5 years after first OFF to subsequent progression.

##### Cumulative burden

Cumulative burden was calculated as the area under the visit OFF-burden score over time using trapezoidal integration. This applies to OFF periods the approach used for cumulative drug exposure in pharmacoepidemiology, where dose and duration are combined into one measure(2), as in studies of cumulative exposure to cardiovascular risk factors(3). It was calculated as follows:

- Part IV assessments were ordered by time from baseline.
- Burden was zero at the first assessment. Items 4.3 and 4.4 were zero at all 22 untreated assessments, so no burden accrued before treatment.
- The burden added between assessments was calculated as the mean of the two scores multiplied by the interval in years.
- One burden-year represented one year at a score of 1.
- Each examination was assigned the burden accumulated to the preceding Part IV assessment (zero if there was none), so its own OFF rating did not contribute to its outcome.
- Accumulation ended at device-aided therapy.

##### Concurrent burden

Concurrent burden was the OFF-burden score at the same visit or the preceding Part IV assessment. Examinations without a preceding assessment were excluded from the lagged analysis. The score was separated into each participant’s mean and the deviation at each visit, with both entered in the model(4). The within-person coefficient therefore estimated whether an examination associated with more OFF than usual for that participant also had a worse outcome. These models assessed outcome level rather than rate of progression.

##### Table SM2. Fluctuation exposures

|  | **First OFF** | **Unpredictable OFF** | **Average burden** | **Cumulative burden** | **Concurrent burden** |
| --- | --- | --- | --- | --- | --- |
| Part IV items | 4.3 | 4.3 and 4.5 | 4.3 + 4.4 | 4.3 + 4.4 | 4.3 + 4.4 |
| Definition | First visit with 4.3 ≥ 1 | First visit with 4.3 ≥ 1 and 4.5 ≥ 2 | Mean score at Part IV visits after the first-OFF visit | Area under the score over time from the first Part IV assessment, up to the previous assessment | Score at the same visit or the previous assessment, split into person mean and deviation from it |
| Varies | Once per person | Once per person | Once per person | From visit to visit | From visit to visit |
| OFF examinations | OFF and untreated | OFF and untreated | OFF and untreated | Treated OFF only | Treated OFF only |
| Enters the model as | Time since first OFF, beyond a spline of disease duration; level-change indicators | As for first OFF | Modifier of the slope after first OFF, alongside two stage markers | Lagged main effect, beyond a spline of disease duration and person-specific duration slopes | Within- and between-person terms in the cumulative-burden model |
| Additional temporal analysis | — | — | Early burden (first 1.5 years) related to the later slope | Lag to the previous assessment | Lagged version |

##### Worked example

The example uses an illustrative participant, not data from the cohort. Part IV is assessed yearly, and the participant is treated throughout.

| **Year** | **Item 4.3** | **Item 4.4** | **Visit score** | **Cumulative burden at this assessment (burden-years)** | **Burden assigned to this visit's examination (lagged)** |
| --- | --- | --- | --- | --- | --- |
| 0 | 0 | 0 | 0 | 0 | 0 (no earlier assessment) |
| 1 | 0 | 0 | 0 | 0 | 0 |
| 2 | 1 | 1 | 2 | 1.0 | 0 |
| 3 | 1 | 2 | 3 | 3.5 | 1.0 |
| 4 | 1 | 0 | 1 | 5.5 | 3.5 |
| 5 | 2 | 2 | 4 | 8.0 | 5.5 |

- **First OFF** is year 2, the first visit with item 4.3 ≥ 1.
- **Average burden** uses years 3 to 5 only: (3 + 1 + 4) / 3 = 2.67. Year 2 is excluded because it was selected for having OFF time.
- **Cumulative burden** was calculated using trapezoidal integration. For example, between years 1 and 2, burden increased by (0 + 2)/2 x 1 = 1.0 burden-year. Applying the same calculation to each subsequent interval gave cumulative values of 3.5, 5.5 and 8.0 burden-years at years 3, 4 and 5, respectively.
- **Lag.** The examination at year 5 is related to the 5.5 burden-years accumulated by year 4, not to the 8.0 that includes its own rating.

### S4. Motor outcomes and daily function

Motor-domain definitions are given in Supplementary Table S1. The total score comprised non-overlapping tremor, rigidity, bradykinesia and axial domains. The axial score included all four PIGD items, so axial and PIGD findings were not independent. The examination-based PIGD score comprised the examination items of the MDS-UPDRS PIGD score(5) and item 3.9 (arising from a chair), included as a lower-limb transfer task. Individual items were also analysed separately. MDS-UPDRS Part II ranged from 0 to 52. Modified Schwab and England scores were sign-reversed so that positive estimates consistently indicated worse function.

### S5. Model specifications

##### General approach

Linear mixed models were fitted using restricted maximum likelihood in lme4, with participant-level random effects and the bobyqa optimiser. Fixed-effect p values used Satterthwaite degrees of freedom from lmerTest, and 95% confidence intervals were calculated as the estimate ±1.96 standard errors. Changes in slope at first OFF were tested by likelihood-ratio tests comparing maximum-likelihood models fitted to the same observations. No adjustment was made for multiple testing; analyses of individual items, other motor domains, concurrent burden and daily function were exploratory.

Motor scores were modelled against disease duration using natural cubic splines with four degrees of freedom. Models with person-specific disease-duration slopes tested whether changes after first OFF occurred within participants rather than reflecting consistently faster progression among those who developed fluctuations.

Baseline age, disease duration at enrolment, putamen SBR and time-varying LEDD were standardised across all 4,581 visits. Average burden, the disease-stage markers, age and the non-motor features were standardised across the examinations in each analysis sample, and putamen SBR was reversed in the average-burden models so that higher values indicated lower binding.

##### Fluctuation onset

Progression from treatment start was estimated separately for the ON and OFF total scores:

score ~ time from treatment start + (1 + time | participant)

Changes in progression after first OFF were estimated using:

score ~ spline(disease duration) + time after first OFF + covariates + random effects

The coefficient for time after first OFF represented the change in annual progression after fluctuation onset, beyond the expected course with disease duration. Models were fitted with a participant random intercept and repeated with person-specific disease-duration slopes. The analyses were repeated using unpredictable OFF as the milestone.

Changes in motor scores at first OFF were estimated relative to each participant’s trajectory before and after the milestone. A corresponding model estimated the change in LEDD at first OFF.

##### Average OFF burden

Among participants with measurements after first OFF, models included average burden, disease duration at first OFF and reversed putamen SBR, together with their interactions with time after first OFF:

score ~ time before first OFF + time after first OFF × (burden + disease duration at first OFF + putamen SBR) + age + sex + (1 | participant)

The burden-by-time interaction estimated the additional annual progression after first OFF per SD increase in average burden. A further model added baseline and post-first-OFF measures of MoCA, SCOPA-AUT, probable RBD, MDS-UPDRS Part I and orthostatic hypotension. Models with and without these non-motor features used the same observations.

To examine temporal ordering, mean burden during the first 1.5 years after first OFF was related to progression after the end of this period. This analysis included participants with at least two subsequent examinations and adjusted for the two disease-stage markers, age and sex.

##### Cumulative burden

Cumulative burden was examined using:

score ~ spline(disease duration) + cumulative burden + covariates + (1 + disease duration | participant)

The cumulative-burden coefficient estimated the difference in score per burden-year, beyond the expected course with disease duration and each participant’s underlying rate of progression. Models with a random intercept only were fitted for comparison.

##### Concurrent burden

Same-visit and previous-visit burden were separated into:

- each participant’s mean burden; and
- the difference between burden at that visit and the participant’s mean.

Both terms were entered in the same model:

score ~ spline(disease duration) + within-person burden + between-person burden + covariates + random effects

The within-person coefficient estimated whether a visit with more OFF than usual for that participant was associated with a worse motor or daily-function score. These models examined differences in outcome level, not rates of progression.

##### Model performance

A model was considered singular when a random-effect variance was estimated as zero. This occurred in some freezing-of-gait models because freezing was uncommon and person-specific progression could not be estimated reliably. These models effectively relied on the random-intercept structure and are identified in Figure 3 and Supplementary Table S4. Models with degenerate or undefined standard errors were considered not to have converged and were not reported.

### S6. Sensitivity analyses

Sensitivity analyses and their corresponding results are summarised in Supplementary Table S2.

###### Onset

- Piecewise model on time from baseline without the disease-duration spline.
- ON examinations from the first 12 months of treatment included.
- Matched comparison (S7).

###### Average burden

- Burden as item 4.3 alone, and as items 4.3 to 4.5.
- Adjustment for time-varying LEDD.
- Person-specific slopes for time.
- PIGD score without freezing of gait.
- ON examinations from the first 12 months of treatment included.
- ON examinations within 3 hours of the last dose (recorded times below 0 or above 24 hours treated as missing).
- Participants with an OFF examination at 80% or more of treated visits, and at least three OFF examinations.
- Adjustment for each participant's score at first OFF (the last examination within the year before first OFF), entered as a main effect and an interaction with time after first OFF.
- Outcome on a log scale, log(score + 1), with and without adjustment for the score at first OFF.
- Items as binary (score above zero; logistic mixed models) and ordinal outcomes (cumulative link mixed models, ordinal package).
- Average burden in tertiles of its participant-level distribution, with a test for trend across tertiles.
- Temporality with early windows of 1 and 2 years, with item 4.3 alone, and in the OFF state.
- Burden and the stage markers also allowed to modify the slope before first OFF.

###### Cumulative burden

- Item 4.3 alone.
- Random intercept only.
- Adjustment for time-varying LEDD, and for time-varying non-motor features at the same visit.
- PIGD on a log scale.
- Items as binary outcomes (logistic mixed models with random intercepts or person-specific duration slopes) and as ordinal outcomes (cumulative link mixed models with random intercepts).

###### Concurrent burden and daily function

- Random intercept only.
- Item 4.3 alone as the exposure.
- For cumulative burden and daily function, adjustment for time-varying LEDD or time-varying non-motor features, with item 4.3 alone as the exposure.

### S7. Matched comparison

Each participant who reached first OFF was matched to participants who had not yet reached it.

- **Landmark.** The first examination at or after first OFF. A score at an examination at least 0.5 years before the landmark was required.
- **Eligible controls.** Examinations of other participants before their own first OFF (or of participants who never reached it), with an earlier score at least 0.5 years before, and within 1 year of disease duration, 1.5 years of time on treatment and 8 years of baseline age. Controls also needed at least one later examination.
- **Selection.** For each candidate participant, the closest examination was chosen by the distance |Δ disease duration| + |Δ baseline age| / 8 + |Δ earlier score| / SD of the score. Up to three candidates with the smallest distance were selected. The same person could serve as a control in more than one set.
- **Follow-up.** Examinations from 4 years before to 5 years after the landmark. Controls were either censored at their own first OFF or followed throughout.
- **Model.** Matched analyses used the following model: y ~ group + τpre + τpost + group:τpre + group:τpost + X + (1 | participant) + (1 | matched set × participant) where τpre and τpost represent time before and after the first-OFF landmark, respectively, and X contains the adjustment covariates. The group-by-time interactions estimated the difference in progression between participants reaching first OFF and matched controls before (group:τpre) and after (group:τpost) the landmark. The group coefficient estimated the difference in score between groups at the landmark. Random intercepts accounted for repeated observations within participants and the matched structure.
- **Inference.** 500 patient-level bootstrap replicates (seed 20261027), resampling participants with all their examinations. Percentile 95% intervals and two-sided bootstrap p values are reported.

### S8. Missing OFF examinations

Availability. At treated visits with an ON examination, the probability that an OFF examination was also available was assessed using a logistic mixed model:

OFF examination available ~ first-OFF status + same-visit ON score + time + covariates + (1 | participant)

The ON score and time were standardised.

Imputation. Missing OFF total scores at treated visits with an ON examination were imputed 20 times using a linear mixed model fitted to visits with both examinations:

OFF total ~ ON total + time on treatment + covariates + (1 | participant)

Imputed values incorporated uncertainty in the fixed effects, participant-level random intercepts and residual error. OFF-state progression from treatment initiation was then estimated with and without imputation, overall and after first and unpredictable OFF. Estimates from the imputed datasets were combined using Rubin’s rules.

The imputation assumed that missingness depended only on variables included in the model. As a further sensitivity analysis, the average-burden model was repeated among participants with an OFF examination at ≥80% of treated visits (S6).

### S9. Software and code

Analyses were run in R 4.5.3, lme4 2.0.1, lmerTest 3.2.1, ordinal 2025.12.29, MASS 7.3.65, ggplot2 and patchwork, with session information on Zenodo. The code, with its run order and the expected values each script checks, is available on Zenodo (<https://doi.org/10.5281/zenodo.24529694>).

### S10. Figure notes

**Figure 1. Derivation of the analysis cohort.**
Of 1,080 participants in the PPMI sporadic Parkinson’s disease subgroup, 803 had at least three MDS-UPDRS Part III examinations in the ON or untreated state, 735 also had at least one Part IV assessment, and 723 also had a baseline putamen SBR. These 723 participants contributed 4,802 visits. 221 visits at or after the start of device-aided therapy were removed (58 participants: deep brain stimulation 55, levodopa–carbidopa intestinal gel 1, foslevodopa–foscarbidopa 1, focused ultrasound 1), leaving 4,581 visits. Of the 723 participants, 452 reached first OFF and 162 reached unpredictable OFF; 358 had an average OFF-burden measure.

PPMI, Parkinson’s Precision Medicine Initiative; SBR, striatal binding ratio.

**Figure 2. Motor examination scores and levodopa-equivalent dose around first OFF.**
(A) Mean MDS-UPDRS Part III total score in ON examinations (circles) and in practically defined OFF or untreated examinations (triangles), by year relative to first OFF. (B) Mean LEDD at treated visits. Values are observed means with 95% CIs among participants who reached first OFF. Visits are grouped to the nearest year from the first-OFF visit (dashed line), so year 0 includes visits within 6 months on either side. ON examinations exclude the first 12 months of treatment. Each point is based on 43 to 269 ON examinations, 72 to 340 OFF or untreated examinations and 89 to 446 LEDD values; the smallest numbers fall at the ends of the window.
CI, confidence interval; LEDD, levodopa-equivalent daily dose; MDS-UPDRS, Movement Disorder Society-sponsored revision of the Unified Parkinson’s Disease Rating Scale.

**Figure 3. OFF burden and decline in the PIGD score and its items.**
(A) Additional annual change in score after first OFF per SD of average OFF burden, in participants who reached first OFF (ON, n = 307; practically defined OFF, including untreated examinations, n = 334). Average burden was the mean of the summed score of items 4.3 and 4.4 at visits after first OFF. Models included lower baseline putamen SBR and disease duration at first OFF as competing markers of disease stage, with adjustment for age and sex. (B) Difference in score per burden-year of cumulative OFF burden, accumulated up to the previous Part IV assessment, beyond a natural cubic spline of disease duration and person-specific slopes for disease duration, at treated visits from 12 months after treatment start (ON, n = 531–532; practically defined OFF, n = 470). One burden-year corresponds to one year at a combined item 4.3 + 4.4 score of 1. Circles show ON examinations and triangles OFF examinations; Open symbols (freezing of gait, panel B) indicate that freezing was too rarely present for the model to estimate each participant’s own rate of change, so these estimates rely on a simpler adjustment. Points are estimates with 95% CIs; positive values indicate faster worsening. Estimates, including non-motor adjustment and the other motor domains, are given in Supplementary Table S4.
CI, confidence interval; MDS-UPDRS, Movement Disorder Society-sponsored revision of the Unified Parkinson’s Disease Rating Scale; PIGD, postural instability and gait difficulty (items 3.9–3.12); SBR, striatal binding ratio; SD, standard deviation.
