## Supplementary Table 3 for "Greater OFF Burden Is Associated with Faster Decline in Balance and Freezing in Parkinson’s Disease"

| **State** | **Out-come** | **Controls** | **Reaching first OFF / controls** | **Excess slope before first OFF (points/year)** | **Level difference at first OFF (points)** | **Excess slope after first OFF (points/year)** |
| --- | --- | --- | --- | --- | --- | --- |
| ON | Total | Censored at own first OFF | 177 / 126 | 0.42 (-0.33 to 1.18); p 0.30 | 1.77 (0.23 to 3.42); p 0.016 | 0.18 (-0.72 to 0.98); p 0.76 |
| ON | Total | Followed throughout | 177 / 126 | 0.18 (-0.62 to 1.03); p 0.69 | 1.52 (0.11 to 3.02); p 0.028 | 0.32 (-0.39 to 0.94); p 0.41 |
| ON | PIGD | Censored at own first OFF | 177 / 125 | 0.058 (-0.057 to 0.170); p 0.36 | 0.514 (0.232 to 0.815); p <0.002 | 0.191 (0.022 to 0.354); p 0.016 |
| ON | PIGD | Followed throughout | 177 / 125 | 0.034 (-0.088 to 0.155); p 0.62 | 0.373 (0.123 to 0.634); p <0.002 | 0.100 (-0.023 to 0.225); p 0.16 |
| OFF | Total | Censored at own first OFF | 388 / 330 | 0.01 (-0.44 to 0.46); p 0.97 | 3.87 (2.89 to 4.85); p <0.002 | 1.09 (0.33 to 1.84); p 0.008 |
| OFF | Total | Followed throughout | 388 / 330 | 0.07 (-0.37 to 0.50); p 0.82 | 3.65 (2.77 to 4.57); p <0.002 | 0.43 (-0.11 to 0.95); p 0.15 |
| OFF | PIGD | Censored at own first OFF | 388 / 340 | 0.072 (-0.010 to 0.154); p 0.080 | 0.656 (0.464 to 0.841); p <0.002 | 0.092 (-0.050 to 0.212); p 0.22 |
| OFF | PIGD | Followed throughout | 388 / 340 | 0.081 (-0.007 to 0.168); p 0.068 | 0.661 (0.472 to 0.853); p <0.002 | -0.023 (-0.124 to 0.068); p 0.68 |

**Supplementary Table S3. Motor scores before, at and after first OFF compared with matched participants who had not yet reached it.**

Each participant at first OFF was matched to up to three participants who had not yet reached it at a comparable visit. Matching was on disease duration (within 1 year), time on treatment (within 1.5 years), baseline age (within 8 years) and the score at the preceding examination. Controls were either censored at their own first OFF or followed throughout. Estimates come from a mixed model with separate slopes before and after the landmark (first OFF, or the matched visit for controls), from 4 years before to 5 years after it. The model was adjusted for baseline age, sex, disease duration at enrolment and putamen SBR, with random intercepts for participant and matched set. Excess slopes are the differences in annual slope between participants reaching first OFF and their controls before and after the landmark. The level difference is the difference in score at the landmark. 95% CIs and p values are from a patient-level bootstrap (500 replicates); p < 0.002 indicates that no replicate crossed zero. OFF denotes practically defined OFF or untreated examinations.
CI, confidence interval; PIGD, postural instability and gait difficulty; SBR, striatal binding ratio.
