## Supplementary Table 1 for "Greater OFF Burden Is Associated with Faster Decline in Balance and Freezing in Parkinson’s Disease"

| **Domain** | **MDS-UPDRS Part III items** |
| --- | --- |
| Tremor (10 scores) | 3.15 postural tremor R, L; 3.16 kinetic tremor R, L; 3.17 rest tremor amplitude RUE, LUE, RLE, LLE, lip/jaw; 3.18 constancy of rest tremor |
| Rigidity (5) | 3.3 rigidity neck, RUE, LUE, RLE, LLE |
| Bradykinesia (10) | 3.4 finger tapping R, L; 3.5 hand movements R, L; 3.6 pronation-supination R, L; 3.7 toe tapping R, L; 3.8 leg agility R, L |
| Axial (8) | 3.1 speech; 3.2 facial expression; 3.9 arising from chair; 3.10 gait; 3.11 freezing of gait; 3.12 postural stability; 3.13 posture; 3.14 body bradykinesia |
| PIGD (4) | 3.9 arising from chair; 3.10 gait; 3.11 freezing of gait; 3.12 postural stability |

**Supplementary Table S1. Motor domain definitions.**

MDS-UPDRS Part III item scores contributing to each domain. The total score is the sum of the tremor, rigidity, bradykinesia and axial domains (33 scores; range 0 to 132). The axial domain contains all four PIGD items, so axial results are not independent of PIGD results. Items rated as unable to rate were set to missing, and a domain score was computed only when all its items were present.
L, left; LLE, left lower extremity; LUE, left upper extremity; MDS-UPDRS, Movement Disorder Society-sponsored revision of the Unified Parkinson’s Disease Rating Scale; PIGD, postural instability and gait difficulty; R, right; RLE, right lower extremity; RUE, right upper extremity.
