## Supplementary Table 2 for "Greater OFF Burden Is Associated with Faster Decline in Balance and Freezing in Parkinson’s Disease"

| **Specification** | **n (ON / OFF)** | **ON estimate (95% CI)** | **ON p** | **OFF estimate (95% CI)** | **OFF p** |
| --- | --- | --- | --- | --- | --- |
| *(A) Change in total-score slope at first OFF (points/year)* | | | | | |
| Primary: random intercept, beyond disease-duration spline | 530 / 721 | 0.30 (-0.04 to 0.64) | 0.08 | 0.10 (-0.20 to 0.40) | 0.51 |
| Person-specific slopes for disease duration | 530 / 721 | 0.09 (-0.38 to 0.55) | 0.71 | 0.19 (-0.28 to 0.65) | 0.43 |
| Piecewise model without disease-duration spline | 530 / 721 | 0.43 (0.10 to 0.75) | 0.011 | -0.05 (-0.32 to 0.22) | 0.72 |
| Including the first 12 months of treatment | 706 / - | 0.22 (-0.07 to 0.51) | 0.13 | - |  |
| *(B) Change in PIGD slope at first OFF (points/year)* | | | | | |
| Primary: random intercept, beyond disease-duration spline | 531 / 721 | 0.077 (0.016 to 0.139) | 0.014 | 0.079 (0.030 to 0.127) | 0.002 |
| Person-specific slopes for disease duration | 531 / 721 | -0.010 (-0.109 to 0.089) | 0.85 | 0.009 (-0.071 to 0.089) | 0.83 |
| Piecewise model without disease-duration spline | 531 / 721 | 0.084 (0.025 to 0.144) | 0.006 | 0.114 (0.070 to 0.158) | <0.001 |
| Including the first 12 months of treatment | 706 / - | 0.064 (0.013 to 0.115) | 0.014 | - |  |
| *(C) Change in slope at unpredictable OFF (points/year)* | | | | | |
| Total score, random intercept | 530 (146) / 721 (162) | 0.18 (-0.24 to 0.60) | 0.4 | -0.19 (-0.63 to 0.26) | 0.41 |
| PIGD, random intercept | 531 (146) / 721 (162) | 0.119 (0.041 to 0.197) | 0.003 | 0.013 (-0.060 to 0.085) | 0.73 |
| PIGD, person-specific slopes for disease duration | 531 (146) / 721 (162) | -0.113 (-0.254 to 0.028) | 0.12 | -0.058 (-0.175 to 0.059) | 0.33 |
| *(D) Average OFF burden after first OFF and PIGD decline (points/year per SD)* | | | | | |
| Primary: items 4.3 + 4.4, stage markers competing | 307 / 334 | 0.071 (0.033 to 0.108) | <0.001 | 0.095 (0.058 to 0.133) | <0.001 |
| + non-motor features | 307 / 334 | 0.078 (0.038 to 0.119) | <0.001 | 0.103 (0.064 to 0.142) | <0.001 |
| Item 4.3 (time OFF) alone | 307 / 334 | 0.068 (0.027 to 0.109) | 0.001 | 0.085 (0.044 to 0.125) | <0.001 |
| Items 4.3 + 4.4 + 4.5 | 307 / 334 | 0.058 (0.021 to 0.095) | 0.002 | 0.082 (0.045 to 0.118) | <0.001 |
| + time-varying LEDD | 307 / 334 | 0.072 (0.034 to 0.111) | <0.001 | 0.095 (0.058 to 0.133) | <0.001 |
| Person-specific slopes for time | 307 / 334 | 0.069 (0.004 to 0.134) | 0.037 | 0.125 (0.070 to 0.181) | <0.001 |
| Outcome: PIGD without freezing | 307 / 334 | 0.052 (0.020 to 0.083) | 0.001 | 0.059 (0.027 to 0.091) | <0.001 |
| Including the first 12 months of treatment | 332 / - | 0.059 (0.026 to 0.092) | <0.001 | - |  |
| ON examinations within 3 h of the last dose | 302 / - | 0.089 (0.048 to 0.130) | <0.001 | - |  |
| OFF examination at 80% or more of treated visits | - / 158 | - |  | 0.070 (0.019 to 0.120) | 0.007 |
| *(E) Average OFF burden and the slope before and after first OFF (points/year per SD)* | | | | | |
| PIGD: slope before first OFF | 307 / 334 | 0.020 (-0.035 to 0.074) | 0.48 | 0.032 (0.001 to 0.064) | 0.046 |
| PIGD: slope after first OFF | 307 / 334 | 0.068 (0.030 to 0.107) | <0.001 | 0.079 (0.040 to 0.119) | <0.001 |
| PIGD: difference, after minus before | 307 / 334 | 0.049 (-0.023 to 0.120) | 0.18 | 0.047 (-0.012 to 0.106) | 0.12 |
| Total score: slope before first OFF | 307 / 334 | 0.189 (-0.111 to 0.488) | 0.22 | 0.120 (-0.066 to 0.306) | 0.21 |
| Total score: slope after first OFF | 307 / 334 | -0.104 (-0.304 to 0.096) | 0.31 | 0.353 (0.125 to 0.582) | 0.002 |
| Total score: difference, after minus before | 307 / 334 | -0.292 (-0.684 to 0.099) | 0.14 | 0.233 (-0.110 to 0.576) | 0.18 |
| *(F) Early OFF burden and the later slope (points/year per SD)* | | | | | |
| Primary: PIGD, early window 1.5 years | 163 / 140 | 0.143 (0.082 to 0.204) | <0.001 | 0.036 (-0.047 to 0.118) | 0.4 |
| PIGD, early window 1 year | 103 / - | 0.168 (0.096 to 0.240) | <0.001 | - |  |
| PIGD, early window 2 years | 139 / - | 0.133 (0.065 to 0.201) | <0.001 | - |  |
| PIGD, item 4.3 alone | 163 / - | 0.111 (0.049 to 0.172) | <0.001 | - |  |
| Total score, early window 1.5 years | 163 / 137 | 0.252 (-0.037 to 0.540) | 0.088 | 0.034 (-0.399 to 0.467) | 0.88 |
| *(G) Cumulative OFF burden, lagged, and PIGD score (points per burden-year)* | | | | | |
| Primary: items 4.3 + 4.4, person-specific slopes for disease duration | 531 / 470 | 0.045 (0.005 to 0.085) | 0.027 | 0.043 (-0.003 to 0.088) | 0.065 |
| Random intercept only | 531 / 470 | 0.074 (0.051 to 0.097) | <0.001 | 0.061 (0.030 to 0.093) | <0.001 |
| Item 4.3 alone | 531 / 470 | 0.062 (-0.023 to 0.147) | 0.15 | 0.059 (-0.035 to 0.154) | 0.22 |
| + time-varying LEDD | 531 / 470 | 0.042 (0.002 to 0.082) | 0.041 | 0.034 (-0.012 to 0.080) | 0.15 |
| + time-varying non-motor features | 517 / 459 | 0.042 (0.007 to 0.077) | 0.017 | 0.057 (0.014 to 0.100) | 0.01 |
| *(H) Cumulative OFF burden, lagged, and total score (points per burden-year)* | | | | | |
| Primary: items 4.3 + 4.4, person-specific slopes for disease duration | 530 / 469 | 0.047 (-0.139 to 0.233) | 0.62 | 0.225 (0.004 to 0.447) | 0.047 |
| Random intercept only | 530 / 469 | 0.130 (0.005 to 0.254) | 0.041 | 0.202 (0.030 to 0.375) | 0.022 |
| Item 4.3 alone | 530 / 469 | -0.033 (-0.434 to 0.368) | 0.87 | 0.391 (-0.072 to 0.855) | 0.099 |
| + time-varying LEDD | 530 / 469 | 0.066 (-0.123 to 0.254) | 0.49 | 0.233 (0.007 to 0.460) | 0.044 |
| + time-varying non-motor features | 516 / 458 | 0.010 (-0.163 to 0.183) | 0.91 | 0.227 (0.009 to 0.445) | 0.042 |
| *(I) Scale and starting level (points/year per SD unless stated)* | | | | | |
| Primary: PIGD, average burden (as panel D) | 307 / 334 | 0.071 (0.033 to 0.108) | <0.001 | 0.095 (0.058 to 0.133) | <0.001 |
| PIGD, log(score + 1) (log points) | 307 / 334 | 0.004 (-0.006 to 0.015) | 0.41 | 0.016 (0.005 to 0.026) | 0.003 |
| PIGD, participants with a score at first OFF, unadjusted | 201 / 273 | 0.070 (0.028 to 0.112) | 0.001 | 0.105 (0.065 to 0.145) | <0.001 |
| PIGD, + own score at first OFF | 201 / 273 | 0.060 (0.021 to 0.100) | 0.003 | 0.086 (0.049 to 0.123) | <0.001 |
| PIGD, log(score + 1) + own score at first OFF (log points) | 201 / 273 | 0.0000 (-0.0110 to 0.0109) | 0.99 | 0.0162 (0.0055 to 0.0269) | 0.003 |
| Postural stability, log(score + 1) + own score at first OFF (log points) | 201 / 273 | 0.0097 (0.0018 to 0.0177) | 0.017 | 0.0069 (-0.0011 to 0.0149) | 0.091 |
| Freezing of gait, log(score + 1) + own score at first OFF (log points) | 204 / 275 | 0.0083 (0.0027 to 0.0140) | 0.004 | 0.0136 (0.0083 to 0.0190) | <0.001 |
| PIGD, cumulative burden, log(score + 1), person-specific slopes (log points per burden-year) | 531 / 470 | 0.0052 (-0.0043 to 0.0147) | 0.28 | 0.0093 (-0.0011 to 0.0197) | 0.079 |
| PIGD, burden tertiles: trend (points/year per tertile) | 307 / 334 | 0.056 (0.010 to 0.101) | 0.016 | 0.082 (0.040 to 0.124) | <0.001 |
| Postural stability, burden tertiles: trend (points/year per tertile) | 307 / 334 | 0.033 (0.015 to 0.051) | <0.001 | 0.018 (0.001 to 0.035) | 0.034 |
| Freezing of gait, burden tertiles: trend (points/year per tertile) | 307 / 334 | 0.023 (0.012 to 0.035) | <0.001 | 0.022 (0.011 to 0.033) | <0.001 |
| *(J) Ordinal and binary item outcomes (odds ratio)* | | | | | |
| Postural stability, average burden, ordinal (per year after first OFF, per SD) | 307 / 334 | did not converge |  | 1.06 (0.98 to 1.14) | 0.18 |
| Postural stability, average burden, score > 0 (per year after first OFF, per SD) | 307 / 334 | did not converge |  | 1.04 (0.96 to 1.13) | 0.36 |
| Postural stability, cumulative burden, ordinal, random intercept (per burden-year) | 531 / 470 | 1.11 (1.05 to 1.16) | <0.001 | 1.05 (0.99 to 1.11) | 0.1 |
| Postural stability, cumulative burden, score > 0, person-specific slopes (per burden-year) | 531 / 470 | 1.06 (1.00 to 1.12) | 0.048 | did not converge |  |
| Postural stability, cumulative burden, score > 0, random intercept (per burden-year) | 531 / 470 | did not converge |  | 1.05 (0.99 to 1.12) | 0.12 |
| Freezing of gait, average burden, ordinal (per year after first OFF, per SD) | 307 / 334 | did not converge |  | 1.07 (0.97 to 1.19) | 0.18 |
| Freezing of gait, average burden, score > 0 (per year after first OFF, per SD) | 307 / 334 | 1.07 (0.96 to 1.20) | 0.24 | 1.08 (0.97 to 1.21) | 0.15 |
| Freezing of gait, cumulative burden, ordinal, random intercept (per burden-year) | 532 / 470 | 1.10 (1.03 to 1.16) | 0.002 | 1.05 (0.98 to 1.12) | 0.17 |
| Freezing of gait, cumulative burden, score > 0, person-specific slopes (per burden-year) | 532 / 470 | 1.17 (1.05 to 1.31) | 0.004 | did not converge |  |
| Freezing of gait, cumulative burden, score > 0, random intercept (per burden-year) | 532 / 470 | 1.11 (1.04 to 1.19) | 0.003 | 1.08 (1.00 to 1.17) | 0.058 |

**Supplementary Table S2. Sensitivity analyses.**
Each panel re-estimates one finding under alternative specifications. The first row of each panel is the primary model, and indented rows are alternatives. Estimates are given for ON examinations and for practically defined OFF or untreated examinations (treated OFF examinations only in panels G, H and the cumulative row of panel I). n is the number of participants (ON / OFF); “-” indicates that a specification applied to one state only.
(A, B) Change in the annual slope of the total and PIGD scores after first OFF, beyond a natural cubic spline of disease duration, adjusted for baseline age, sex, disease duration at enrolment and putamen SBR (Table 2A). Alternatives add person-specific slopes for disease duration, replace the spline with a piecewise model, or include ON examinations from the first 12 months of treatment.
(C) The same models anchored at unpredictable OFF; numbers reaching it are in brackets.
(D) Additional annual change in PIGD score after first OFF per SD of average OFF burden, with lower baseline putamen SBR and disease duration at first OFF as competing stage markers (Table 2B). Alternatives change the burden measure, add adjustment, change the random effects or the outcome, or restrict the examinations or participants.
(E) A single model in which burden and the stage markers also modify the slope before first OFF, giving the association of burden with the slopes before and after first OFF and their difference.
(F) Association of mean OFF burden in an early window after first OFF with the slope after that window.
(G, H) Difference in score per burden-year of cumulative OFF burden, accumulated up to the previous Part IV assessment, beyond a disease-duration spline and person-specific slopes for disease duration, at treated visits from 12 months after treatment start (Table 2B).
(I) Average-burden models with the outcome on a log scale (log(score + 1)), with adjustment for each participant’s own score at the last examination within the year before first OFF (main effect and interaction with the slope after first OFF), and with average burden in tertiles (0–1.00, 1.17–2.33 and 2.38–7.00). Level-adjusted models are restricted to participants with such a score, and an unadjusted estimate in the same participants is shown for comparison. Tertile rows give a linear trend across tertiles. The slopes after first OFF in the low, middle and high tertiles (points/year) were 0.266, 0.224 and 0.357 (ON) and 0.252, 0.261 and 0.406 (OFF) for PIGD; 0.087, 0.042 and 0.136 (ON) and 0.091, 0.052 and 0.119 (OFF) for postural stability; and 0.016, 0.047 and 0.064 (ON) and 0.041, 0.053 and 0.083 (OFF) for freezing of gait.
(J) Postural stability and freezing of gait analysed as ordinal outcomes (cumulative link mixed models) or as present versus absent (score > 0; logistic mixed models), with the fixed effects of panels D and G. Estimates are odds ratios per year after first OFF per SD of average burden, or per burden-year of cumulative burden. Models that did not converge (degenerate or undefined standard errors) are not reported.
Positive estimates, or odds ratios above 1, indicate faster worsening. P values are from likelihood-ratio tests for changes in slope (A–C), Wald z tests for odds ratios (J), and t tests with Satterthwaite degrees of freedom otherwise.
CI, confidence interval; LEDD, levodopa-equivalent daily dose; MoCA, Montreal Cognitive Assessment; PIGD, postural instability and gait difficulty (MDS-UPDRS items 3.9–3.12); RBD, REM sleep behaviour disorder; SBR, striatal binding ratio; SCOPA-AUT, Scales for Outcomes in Parkinson’s Disease–Autonomic Dysfunction; SD, standard deviation.
