## Supplementary Table 4 for "Greater OFF Burden Is Associated with Faster Decline in Balance and Freezing in Parkinson’s Disease"

**Panel A**

| **Outcome** | **State** | **N** | **Slope before first OFF** | **Average burden, per SD (95% CI)** | **p** | **% of slope before first OFF** | **+ non-motor (95% CI)** | **p (+ non-motor)** | **Early burden and later slope (95% CI)** | **p (temporality)** | **N (temporality)** |
| --- | --- | --- | --- | --- | --- | --- | --- | --- | --- | --- | --- |
| PIGD | ON | 307 | 0.205 | 0.071 (0.033 to 0.108) | <0.001 | 34 | 0.078 (0.038 to 0.119) | <0.001 | 0.143 (0.082 to 0.204) | <0.001 | 163 |
| PIGD | OFF | 334 | 0.212 | 0.095 (0.058 to 0.133) | <0.001 | 45 | 0.103 (0.064 to 0.142) | <0.001 | 0.036 (-0.047 to 0.118) | 0.4 | 140 |
| PIGD without freezing | ON | 307 | 0.179 | 0.052 (0.020 to 0.083) | 0.001 | 29 | 0.053 (0.019 to 0.087) | 0.002 | 0.108 (0.058 to 0.159) | <0.001 | 163 |
| PIGD without freezing | OFF | 334 | 0.188 | 0.059 (0.027 to 0.091) | <0.001 | 31 | 0.064 (0.030 to 0.098) | <0.001 | 0.004 (-0.066 to 0.074) | 0.91 | 140 |
| 3.9 Arising from chair | ON | 307 | 0.059 | 0.006 (-0.006 to 0.019) | 0.33 | 11 | -0.002 (-0.015 to 0.011) | 0.73 | 0.030 (0.011 to 0.050) | 0.003 | 168 |
| 3.9 Arising from chair | OFF | 334 | 0.064 | 0.007 (-0.007 to 0.020) | 0.34 | 10 | 0.005 (-0.009 to 0.019) | 0.52 | -0.006 (-0.036 to 0.024) | 0.69 | 147 |
| 3.10 Gait | ON | 307 | 0.081 | 0.015 (0.002 to 0.028) | 0.022 | 19 | 0.010 (-0.004 to 0.023) | 0.16 | 0.031 (0.012 to 0.049) | 0.001 | 168 |
| 3.10 Gait | OFF | 334 | 0.085 | 0.016 (0.003 to 0.029) | 0.016 | 19 | 0.016 (0.002 to 0.030) | 0.024 | 0.010 (-0.016 to 0.036) | 0.44 | 147 |
| 3.11 Freezing of gait | ON | 307 | 0.03 | 0.024 (0.014 to 0.033) | <0.001 | 80 | 0.023 (0.013 to 0.033) | <0.001 | 0.043 (0.027 to 0.060) | <0.001 | 168 |
| 3.11 Freezing of gait | OFF | 334 | 0.023 | 0.026 (0.016 to 0.036) | <0.001 | 114 | 0.027 (0.017 to 0.037) | <0.001 | 0.008 (-0.019 to 0.035) | 0.57 | 147 |
| 3.12 Postural stability | ON | 307 | 0.04 | 0.037 (0.022 to 0.052) | <0.001 | 94 | 0.038 (0.022 to 0.055) | <0.001 | 0.055 (0.029 to 0.081) | <0.001 | 163 |
| 3.12 Postural stability | OFF | 334 | 0.039 | 0.024 (0.009 to 0.039) | 0.002 | 62 | 0.031 (0.015 to 0.047) | <0.001 | -0.004 (-0.040 to 0.033) | 0.84 | 140 |
| Axial | ON | 307 | 0.428 | 0.067 (0.002 to 0.131) | 0.044 | 16 | 0.082 (0.011 to 0.152) | 0.024 | 0.135 (0.033 to 0.237) | 0.009 | 163 |
| Axial | OFF | 334 | 0.511 | 0.122 (0.059 to 0.184) | <0.001 | 24 | 0.123 (0.058 to 0.189) | <0.001 | 0.022 (-0.110 to 0.154) | 0.75 | 139 |
| Bradykinesia | ON | 307 | 0.335 | 0.052 (-0.042 to 0.146) | 0.28 | 16 | -0.022 (-0.121 to 0.078) | 0.67 | 0.187 (0.050 to 0.325) | 0.008 | 168 |
| Bradykinesia | OFF | 334 | 0.701 | 0.081 (-0.023 to 0.185) | 0.13 | 12 | 0.051 (-0.061 to 0.163) | 0.37 | 0.010 (-0.201 to 0.220) | 0.93 | 146 |
| Rigidity | ON | 307 | -0.026 | -0.068 (-0.125 to -0.012) | 0.017 | 260* | -0.077 (-0.139 to -0.014) | 0.017 | -0.009 (-0.092 to 0.074) | 0.84 | 164 |
| Rigidity | OFF | 334 | 0.362 | 0.056 (-0.004 to 0.116) | 0.068 | 15 | 0.016 (-0.049 to 0.081) | 0.63 | 0.016 (-0.100 to 0.132) | 0.79 | 141 |
| Tremor | ON | 307 | -0.187 | -0.095 (-0.157 to -0.033) | 0.003 | 51* | -0.101 (-0.168 to -0.034) | 0.003 | -0.057 (-0.145 to 0.031) | 0.21 | 167 |
| Tremor | OFF | 334 | 0.373 | 0.099 (0.024 to 0.175) | 0.01 | 27 | 0.091 (0.009 to 0.173) | 0.029 | -0.059 (-0.222 to 0.103) | 0.47 | 145 |

**Panel B**

| **Outcome** | **State** | **N** | **Slope change at first OFF, random intercept (95% CI)** | **p (RI)** | **Slope change at first OFF, person-specific duration slopes (95% CI)** | **p (PS)** | **N (cumulative)** | **Cumulative burden, per burden-year (95% CI)** | **p (cumulative)** |
| --- | --- | --- | --- | --- | --- | --- | --- | --- | --- |
| PIGD | ON | 531 | 0.077 (0.016 to 0.139) | 0.014 | -0.010 (-0.109 to 0.089) | 0.85 | 531 | 0.045 (0.005 to 0.085) | 0.027 |
| PIGD | OFF | 721 | 0.079 (0.030 to 0.127) | 0.002 | 0.009 (-0.071 to 0.089) | 0.83 | 470 | 0.043 (-0.003 to 0.088) | 0.065 |
| PIGD without freezing | ON | 531 | 0.048 (-0.004 to 0.101) | 0.072 | -0.007 (-0.090 to 0.077) | 0.87 | 531 | 0.033 (-0.001 to 0.066) | 0.054 |
| PIGD without freezing | OFF | 721 | 0.059 (0.017 to 0.102) | 0.006 | 0.012 (-0.059 to 0.082) | 0.75 | 470 | 0.031 (-0.007 to 0.070) | 0.11 |
| 3.9 Arising from chair | ON | 532 | 0.010 (-0.011 to 0.030) | 0.36 | 0.003 (-0.027 to 0.033) | 0.83 | 532 | 0.008 (-0.005 to 0.020) | 0.23 |
| 3.9 Arising from chair | OFF | 721 | 0.018 (0.000 to 0.036) | 0.045 | 0.017 (-0.011 to 0.046) | 0.23 | 470 | 0.004 (-0.011 to 0.019) | 0.61 |
| 3.10 Gait | ON | 532 | -0.004 (-0.026 to 0.017) | 0.7 | -0.011 (-0.040 to 0.018) | 0.45 | 532 | 0.005 (-0.007 to 0.016) | 0.44 |
| 3.10 Gait | OFF | 722 | 0.009 (-0.009 to 0.028) | 0.32 | 0.012 (-0.015 to 0.040) | 0.38 | 470 | 0.012 (-0.002 to 0.025) | 0.087 |
| 3.11 Freezing of gait | ON | 532 | 0.024 (0.011 to 0.038) | <0.001 | 0.007 (-0.013 to 0.026) [singular] | 0.5 | 532 | 0.013 (0.004 to 0.022) [singular] | 0.004 |
| 3.11 Freezing of gait | OFF | 722 | 0.027 (0.015 to 0.039) | <0.001 | 0.016 (-0.003 to 0.035) [singular] | 0.1 | 470 | 0.014 (0.002 to 0.026) [singular] | 0.02 |
| 3.12 Postural stability | ON | 531 | 0.034 (0.010 to 0.058) | 0.006 | 0.036 (0.001 to 0.072) | 0.048 | 531 | 0.024 (0.009 to 0.039) | 0.001 |
| 3.12 Postural stability | OFF | 722 | 0.037 (0.018 to 0.057) | <0.001 | 0.014 (-0.019 to 0.047) | 0.4 | 470 | 0.019 (0.001 to 0.037) | 0.034 |

**Supplementary Table S4. OFF burden, fluctuation onset and decline by PIGD item and motor domain.**

(A) Average OFF burden by PIGD item and motor domain, among participants who reached first OFF. For each outcome, the table gives the annual slope before first OFF and the additional annual change after first OFF per SD of average OFF burden, with lower baseline putamen SBR and disease duration at first OFF as competing stage markers and adjustment for age and sex (as in Table 2B). This estimate is also expressed as a percentage of the slope before first OFF; the asterisk marks percentages that are not meaningful because that slope was negative. The table also gives the estimate with the five non-motor features added, and the association of mean OFF burden in the first 1.5 years after first OFF with the slope after that window (temporality), with its own n. The axial domain contains all four PIGD items.

(B) PIGD items and the PIGD score without freezing. The change in annual slope after first OFF beyond a natural cubic spline of disease duration is given with a random intercept and with person-specific slopes for disease duration, with p values from likelihood-ratio tests. The difference in score per burden-year of cumulative OFF burden is given as in Table 2B. [singular] marks models in which freezing was too rarely present to estimate each participant’s own rate of change. OFF denotes practically defined OFF or untreated examinations (cumulative burden: treated OFF examinations only). Estimates are in MDS-UPDRS points, and other p values are from t tests with Satterthwaite degrees of freedom.

CI, confidence interval; MDS-UPDRS, Movement Disorder Society-sponsored revision of the Unified Parkinson’s Disease Rating Scale; PIGD, postural instability and gait difficulty; SBR, striatal binding ratio; SD, standard deviation.
