## Supplementary Table 5 for "Greater OFF Burden Is Associated with Faster Decline in Balance and Freezing in Parkinson’s Disease"

**(A) Concurrent OFF burden and MDS-UPDRS Part III (points per point of OFF burden)**

| **Outcome and timing** | **n (participants / examinations)** | **Within person (95% CI)** | **p** | **Between person (95% CI)** | **p** |
| --- | --- | --- | --- | --- | --- |
| ON PIGD, same visit | 531 / 2,085 | 0.071 (0.016 to 0.126) | 0.012 | 0.069 (−0.056 to 0.195) | 0.28 |
| ON PIGD, previous visit | 521 / 2,051 | 0.053 (−0.007 to 0.113) | 0.086 | 0.115 (−0.042 to 0.271) | 0.15 |
| ON total score, same visit | 530 / 2,078 | 0.15 (−0.16 to 0.47) | 0.34 | 0.39 (−0.43 to 1.21) | 0.35 |
| ON total score, previous visit | 520 / 2,044 | −0.11 (−0.45 to 0.23) | 0.53 | 0.02 (−1.00 to 1.05) | 0.97 |
| OFF PIGD, same visit | 468 / 1,534 | 0.172 (0.107 to 0.238) | <0.001 | 0.195 (0.071 to 0.319) | 0.002 |
| OFF PIGD, previous visit | 461 / 1,525 | 0.084 (0.010 to 0.158) | 0.025 | 0.282 (0.124 to 0.440) | <0.001 |
| OFF total score, same visit | 467 / 1,525 | 1.07 (0.69 to 1.44) | <0.001 | 2.09 (1.30 to 2.89) | <0.001 |
| OFF total score, previous visit | 460 / 1,516 | 0.21 (−0.21 to 0.63) | 0.33 | 1.59 (0.57 to 2.61) | 0.002 |

**(B) Concurrent OFF burden and daily function (points per point of OFF burden)**

| **Outcome, timing and specification** | **n (participants / visits)** | **Within person (95% CI)** | **p** | **Between person (95% CI)** | **p** |
| --- | --- | --- | --- | --- | --- |
| MDS-UPDRS Part II, same visit: Primary: items 4.3 + 4.4 | 536 / 2,330 | 0.48 (0.34 to 0.63) | <0.001 | 1.35 (0.93 to 1.77) | <0.001 |
| MDS-UPDRS Part II, same visit: Random intercept only | 536 / 2,330 | 0.51 (0.36 to 0.66) | <0.001 | 1.38 (0.96 to 1.81) | <0.001 |
| MDS-UPDRS Part II, same visit: Item 4.3 alone | 536 / 2,331 | 0.72 (0.43 to 1.01) | <0.001 | 1.96 (1.05 to 2.87) | <0.001 |
| MDS-UPDRS Part II, previous visit: Primary: items 4.3 + 4.4 | 534 / 2,335 | −0.01 (−0.17 to 0.15) | 0.90 | 1.23 (0.69 to 1.76) | <0.001 |
| MDS-UPDRS Part II, previous visit: Random intercept only | 534 / 2,335 | 0.10 (−0.06 to 0.26) | 0.22 | 1.28 (0.74 to 1.82) | <0.001 |
| MDS-UPDRS Part II, previous visit: Item 4.3 alone | 534 / 2,335 | −0.09 (−0.38 to 0.21) | 0.57 | 1.78 (0.76 to 2.81) | <0.001 |
| Schwab and England, same visit: Primary: items 4.3 + 4.4 | 538 / 2,342 | 0.65 (0.36 to 0.94) | <0.001 | 2.01 (1.38 to 2.64) | <0.001 |
| Schwab and England, same visit: Random intercept only | 538 / 2,342 | 0.93 (0.61 to 1.25) | <0.001 | 2.21 (1.55 to 2.88) | <0.001 |
| Schwab and England, same visit: Item 4.3 alone | 538 / 2,343 | 0.94 (0.34 to 1.54) | 0.002 | 3.46 (2.10 to 4.83) | <0.001 |
| Schwab and England, previous visit: Primary: items 4.3 + 4.4 | 536 / 2,346 | 0.41 (0.10 to 0.73) | 0.010 | 2.01 (1.23 to 2.79) | <0.001 |
| Schwab and England, previous visit: Random intercept only | 536 / 2,346 | 0.81 (0.46 to 1.16) | <0.001 | 2.10 (1.30 to 2.91) | <0.001 |
| Schwab and England, previous visit: Item 4.3 alone | 536 / 2,346 | 0.38 (−0.23 to 0.99) | 0.22 | 2.85 (1.36 to 4.34) | <0.001 |

**(C) Accumulated OFF burden and daily function (points per burden-year)**

| **Outcome and specification** | **n (participants / visits)** | **Estimate (95% CI)** | **p** |
| --- | --- | --- | --- |
| MDS-UPDRS Part II: Primary: items 4.3 + 4.4 | 542 / 2,388 | −0.040 (−0.129 to 0.050) | 0.39 |
| MDS-UPDRS Part II: Item 4.3 alone | 542 / 2,388 | −0.047 (−0.242 to 0.148) | 0.64 |
| MDS-UPDRS Part II: Item 4.3 alone, random intercept only | 542 / 2,388 | 0.164 (0.041 to 0.288) | 0.009 |
| MDS-UPDRS Part II: Item 4.3 alone, + time-varying LEDD | 542 / 2,388 | −0.023 (−0.220 to 0.174) | 0.82 |
| MDS-UPDRS Part II: Item 4.3 alone, + time-varying non-motor features | 529 / 2,204 | 0.094 (−0.066 to 0.254) | 0.25 |
| Schwab and England: Primary: items 4.3 + 4.4 | 544 / 2,399 | 0.138 (−0.058 to 0.334) | 0.17 |
| Schwab and England: Item 4.3 alone | 544 / 2,399 | 0.183 (−0.241 to 0.607) | 0.40 |
| Schwab and England: Item 4.3 alone, random intercept only | 544 / 2,399 | 0.426 (0.175 to 0.678) | <0.001 |
| Schwab and England: Item 4.3 alone, + time-varying LEDD | 544 / 2,399 | 0.177 (−0.250 to 0.605) | 0.42 |
| Schwab and England: Item 4.3 alone, + time-varying non-motor features | 529 / 2,206 | 0.362 (0.012 to 0.711) | 0.043 |

**Supplementary Table S5. OFF burden at the same and previous visit, and accumulated OFF burden, in relation to motor scores and daily function.**

(A, B) Concurrent OFF burden was the summed score of MDS-UPDRS items 4.3 and 4.4 at the same visit, or at the previous Part IV assessment (previous visit). It was split into each participant’s mean (between person) and the deviation of each visit from that mean (within person), and both terms were entered in the same model. The within-person estimate is the difference in score when a participant had one point more OFF burden than usual. Models included a natural cubic spline of disease duration, adjustment for baseline age, sex, disease duration at enrolment and putamen SBR, and person-specific slopes for disease duration. Part III models used treated examinations from 12 months after treatment start: ON examinations at visits with a Part IV assessment, and treated OFF examinations only. Daily-function models used one MDS-UPDRS Part II and one Schwab and England rating per treated visit from 12 months after treatment start. Alternatives refit the primary model with a random intercept only, or with item 4.3 alone as the exposure.
(C) Difference in daily-function score per burden-year of cumulative OFF burden, accumulated up to the previous Part IV assessment, with the same spline, covariates and person-specific slopes for disease duration. Alternatives use item 4.3 alone, with a random intercept only, or with added adjustment for time-varying LEDD or time-varying non-motor features (MoCA, SCOPA-AUT, probable RBD, MDS-UPDRS Part I and orthostatic hypotension at the same visit).
Schwab and England scores were sign-reversed, so positive estimates indicate worse function throughout. Bold rows are the primary specification. P values are from t tests with Satterthwaite degrees of freedom. None of the models had a singular fit.
CI, confidence interval; LEDD, levodopa-equivalent daily dose; MDS-UPDRS, Movement Disorder Society-sponsored revision of the Unified Parkinson’s Disease Rating Scale; MoCA, Montreal Cognitive Assessment; PIGD, postural instability and gait difficulty; RBD, REM sleep behaviour disorder; SBR, striatal binding ratio; SCOPA-AUT, Scales for Outcomes in Parkinson’s Disease–Autonomic Dysfunction.
