## Supplementary Table 6 for "Greater OFF Burden Is Associated with Faster Decline in Balance and Freezing in Parkinson’s Disease"

|  | **Observed examinations (95% CI)** | **With imputation of missing examinations (95% CI)** | **Underestimate (%)** |
| --- | --- | --- | --- |
| All treated participants | 1.79 (1.58 to 2.01) | 1.94 (1.72 to 2.15) | 7 |
| After first OFF | 1.63 (1.33 to 1.93) | 1.93 (1.66 to 2.21) | 15 |
| After unpredictable OFF | 1.26 (0.72 to 1.80) | 1.64 (1.16 to 2.12) | 23 |

**Supplementary Table S6. Effect of missing OFF examinations on estimated OFF progression.**

Annual progression of the practically defined OFF total score from treatment start, using observed examinations only and after multiple imputation of missing OFF scores. Missing scores were imputed 20 times from the same-visit ON score, time on treatment and baseline covariates, and estimates were combined by Rubin’s rules. The underestimate is the difference between the imputed and observed rates as a percentage of the imputed rate. An OFF examination was available at 2,235 of 3,266 treated visits (68.4%). In a logistic mixed model adjusted for time, phase (before or after first OFF), baseline age, sex, disease duration at enrolment and putamen SBR, each SD higher same-visit ON score was associated with lower odds of an OFF examination (odds ratio 0.38, 95% CI 0.31 to 0.47). Imputation assumes that OFF scores were missing at random given these variables.
CI, confidence interval; SBR, striatal binding ratio; SD, standard deviation.
